# AI-derived quantitative histologic measures of CKD are associated with kidney failure across native and allograft kidney biopsy cohorts

**DOI:** 10.64898/2026.11.30.26368754

**Authors:** Aleksandar Denic, Aidan F. Mullan, Syed Khooshal Fareeduddin, Lucas Stetzik, Nicholas B. Larson, Muhammad S. Asghar, Walter D. Park, Byron H. Smith, Mariam P. Alexander, Fadi E. Salem, Maxwell L. Smith, Laura Barisoni, Mark D. Stegall, Andrew D. Rule

**Author notes:** Correspondence and offprint requests to: Andrew D. Rule Mayo Clinic 200 1^st^ St SW Rochester, MN 55905.

## Abstract

**Background:** Histologic analysis of kidney biopsy tissue provides prognostic information beyond eGFR and proteinuria, but semiquantitative visual assessment is coarse and variably reproducible. We used a multiclass artificial intelligence (AI) model to derive pathology-anchored quantitative measures and identify those jointly associated with subsequent kidney failure.

**Methods:** Using Aiforia Create, we retrained and expanded a prior segmentation model to identify 25 structural classes in 434 periodic acid-Schiff (PAS)-stained whole-slide images from native kidney, allograft, donor, and nephrectomy tissue acquired across multiple Mayo Clinic sites and scanners. AI segmentations were converted into quantitative measures across five chronicity domains: nephron enlargement, nephron scarring, arteriosclerosis, peritubular capillary rarefaction, and tubulointerstitial inflammation. LASSO regression in the clinically indicated native and allograft biopsy cohorts selected measures jointly associated with 5-year kidney failure risk. The same selected measures were refit in a 5-year surveillance allograft biopsy cohort.

**Results:** AI-human F1 agreement met the prespecified noninferiority criterion relative to interhuman agreement for 22 of 25 classes. LASSO retained eight measures: mean proximal tubular area; proportions of normal and ischemic glomeruli among non-globally sclerosed glomeruli; interstitium and tubular atrophy area fraction; percentage of arterioles with hyalinosis; mean peritubular capillary area; inflammation area fraction; and inflammation foci density. Most multivariable associations were directionally consistent across the three cohorts. When added to age, sex, eGFR, and urine protein, these measures increased the optimism-adjusted C statistic from 0.807 to 0.844 (p=0.002), 0.782 to 0.798 (p=0.12), and 0.842 to 0.875 (p=0.05) in clinically indicated native (n=349), clinically indicated allograft (n=214), and 5-year surveillance allograft (n=905) biopsy cohorts, respectively.

**Conclusions:** Across clinically indicated native and allograft kidney biopsies, AI-derived quantitative measures of histologic CKD spanning nephron enlargement, nephron scarring, arteriosclerosis, peritubular capillary rarefaction, and tubulointerstitial inflammation were jointly associated with kidney failure. These measures may complement conventional biopsy assessment.

## Introduction

Histologic analysis of kidney biopsy tissue provides diagnostic and prognostic information. Beyond identifying disease etiology, it helps characterize the cumulative burden of structural injury that occurs with aging and disease. Semiquantitative assessment of glomerulosclerosis, interstitial fibrosis and tubular atrophy (IFTA), arteriosclerosis, and inflammatory lesions can provide prognostic information beyond eGFR and proteinuria.^1–4^ However, visual scoring is coarse, subject to interobserver variability, and does not precisely capture continuous structural characteristics.^5–7^

To characterize histologic CKD, quantitative morphometry can capture continuous and spatial characteristics that are difficult to estimate reproducibly by visual grading alone. These include nephron size, IFTA foci density, arteriolar hyalinosis burden, peritubular capillary size and density, and the number and total area of inflammatory foci in the tubulointerstitium. In prior studies of native and allograft kidney biopsies, such measures improved or complemented semiquantitative visual scores for predicting kidney failure or allograft loss.^2, 8–10^ Automated image-analysis studies have likewise shown that artificial intelligence (AI)-derived features can provide reproducible quantitative measurements and complement conventional pathology scores in predicting kidney outcomes.^11–15^ Manual morphometry, however, requires extensive and time-consuming annotation and is difficult to scale.

Deep-learning segmentation offers a reproducible, high-throughput approach to whole-slide images. Published kidney models have segmented kidney structures and quantified interstitial fibrosis, tubular atrophy, glomerulosclerosis, arteriosclerosis, peritubular capillaries, and tubulointerstitial inflammation, identifying image-derived measures associated with native kidney and allograft outcomes.^11–21^

In prior work, we trained a 20-class segmentation model to quantify nephron size and nephrosclerosis in living-donor implantation biopsies and in non-neoplastic parenchymal wedge sections from patients who underwent radical nephrectomy.^17^ In the present study, we retrained this model on a more heterogeneous image set and expanded the hierarchy to 25 classes to capture additional glomerular, tubular, microvascular, and inflammatory features relevant to native and allograft biopsies.

We therefore used multiclass segmentation of whole slide images to derive quantitative measures across five chronicity domains: nephron enlargement, nephron scarring, arteriosclerosis, peritubular capillary rarefaction, and tubulointerstitial inflammation. Because acute and chronic processes can coexist on kidney biopsy, particularly within tubulointerstitial inflammation, some measured abnormalities were not exclusively chronic. Our primary objective was to identify measures jointly associated with 5-year kidney failure risk in clinically indicated native and allograft kidney biopsies. We then assessed the consistency of these associations in 5-year surveillance allograft biopsies obtained without acute allograft dysfunction or another clinical indication, a setting less enriched for clinically overt active injury. As a secondary analysis, we translated the selected continuous measures into a point-based summary to characterize data-derived risk thresholds and prognostic weights within the development cohorts.

## Methods

### Study populations

This retrospective medical-record and histology-image study was approved by the Mayo Clinic Institutional Review Board with a waiver of informed consent and adhered to the principles of the Declaration of Istanbul. We included three adult biopsy cohorts with available PAS-stained images (**Figure 1**): (1) Olmsted County, Minnesota residents who underwent a clinically indicated native kidney biopsy from 1993 through 2015, with follow-up through 2021;2 (2) Mayo Clinic Minnesota kidney allograft recipients who underwent a clinically indicated biopsy approximately 3-6 years after transplantation between 2003 and 2019, with follow-up through 2024; and (3) Mayo Clinic Minnesota kidney allograft recipients who underwent a 5-year surveillance biopsy without acute kidney dysfunction or another clinical indication between 2005 and 2018, with follow-up through 2024.^9, 21^ Cohort-specific exclusions are shown in Figure 1 and included lack of serum creatinine at biopsy, dialysis before biopsy, unavailable histology images, absence of glomeruli, or severe image artifact.

**Figure 1.**
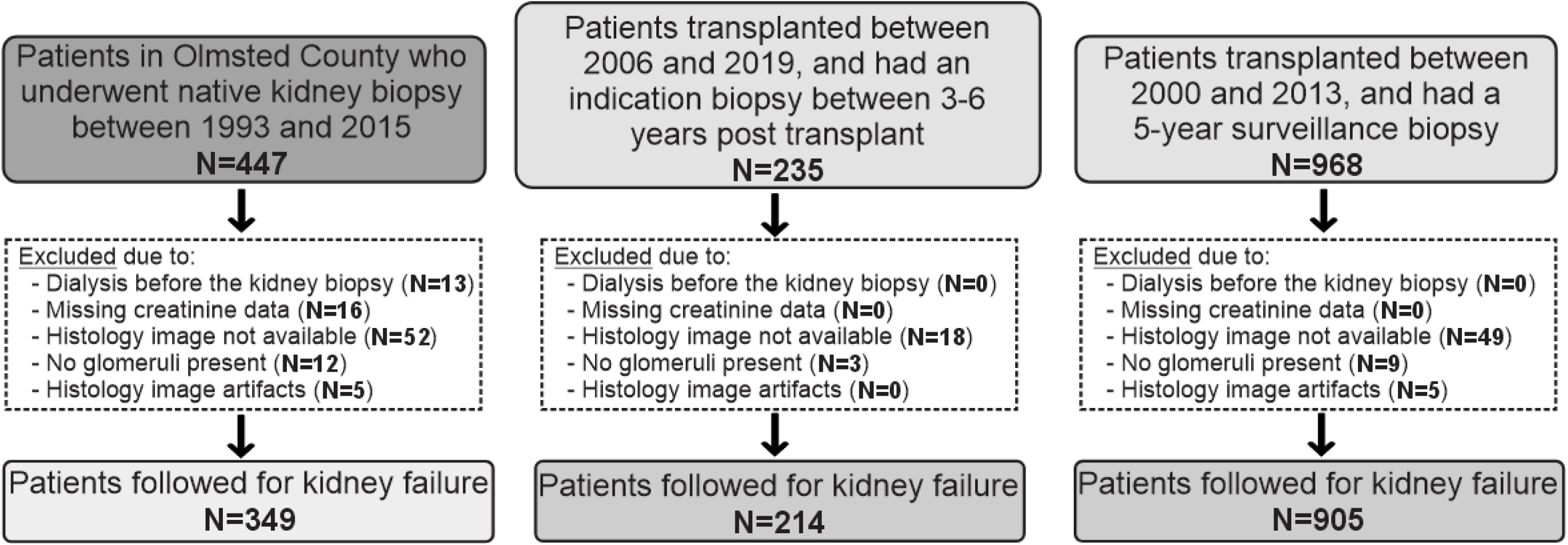
Selection of the three biopsy cohorts followed for kidney failure. Kidney failure was defined as a composite of sustained eGFR <20 mL/min/1.73 m² for at least 90 days, maintenance dialysis for at least 90 days, or kidney transplantation or retransplantation.

### Clinical characteristics and outcomes

Demographic and clinical characteristics at the time of biopsy were obtained by electronic extraction and manual medical-record review. Variables included age, sex, race, body mass index (BMI), diabetes mellitus, and hypertension. Kidney function measures were serum creatinine-based eGFR calculated with the 2021 CKD-EPI creatinine equation^22^ and 24-hour urine protein excretion, measured in allograft recipients and estimated from a spot urine protein-to-osmolality ratio in the native kidney biopsy cohort.^23^ Allograft variables included HLA mismatches, delayed graft function (dialysis within 7 days after transplantation), any prior rejection, and BK polyomavirus nephropathy. Kidney failure was defined as a composite of the first occurrence of sustained eGFR <20 mL/min/1.73 m² for at least 90 days, maintenance dialysis for at least 90 days, or kidney transplantation or retransplantation. The eGFR threshold of <20 mL/min/1.73 m² was chosen because patients are often referred for preemptive kidney transplantation at this level of kidney function. Temporary dialysis or an eGFR <20 mL/min/1.73 m² followed by recovery within 90 days did not meet the endpoint. Death was treated as a censoring event.

### Multiclass segmentation model development and validation

We retrained and expanded our previously reported 20-class segmentation model in Aiforia Create using 434 PAS-stained whole slide images from native kidney, allograft, donor, and nephrectomy tissue (**Supplemental Table 1**).17 The revised hierarchy contained 25 nested structural classes (**Figure 2**), including individual atrophic tubules rather than clusters, peritubular capillaries, tubulointerstitial inflammation foci, and normal, ischemic, and other abnormal subclasses of non-globally sclerosed glomeruli. In an internal held-out test set of 10 images (5 native kidney and 5 allograft biopsies), seven annotators, including four renal pathologists, generated reference annotations. AI-human F1 agreement met the prespecified noninferiority criterion (p<0.05) relative to interhuman agreement for 22 of 25 classes; the exceptions were arteriolar hyalinosis (p=0.05), arterial intimal thickening (p=0.46) and medulla (p=0.83) (**Supplemental Table 2**). The validated model was then applied to the three outcome cohorts without any human correction of model detections.

**Figure 2.**
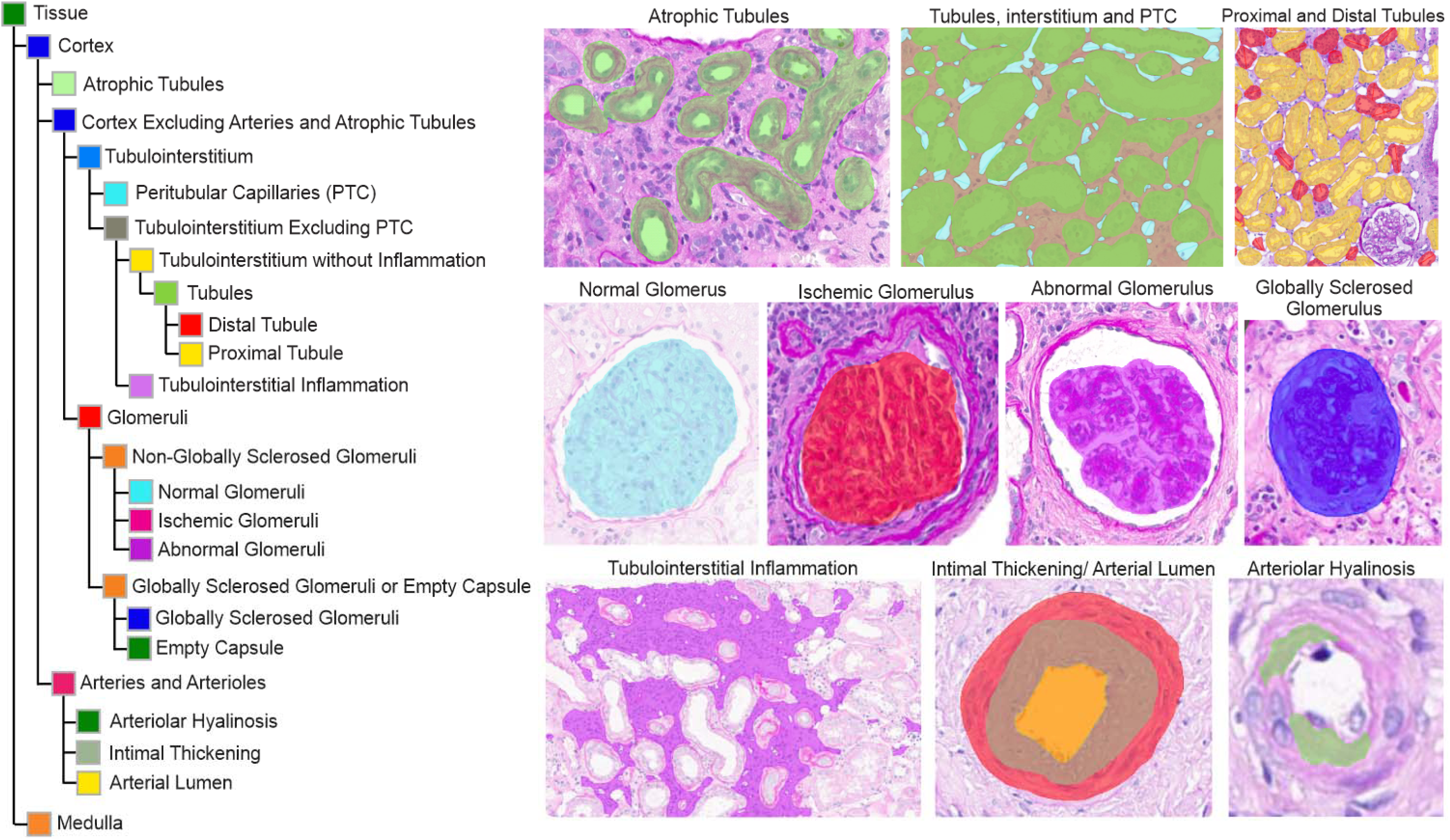
Multiclass segmentation model applied to kidney histology whole-slide images. The layer hierarchy and representative detections are shown for atrophic tubules; PTCs and surrounding tubulointerstitium; proximal and distal tubules; normal, ischemic, other abnormal, and globally sclerosed glomeruli; tubulointerstitial inflammation; arterial intimal thickening and lumen; and arteriolar hyalinosis. PTC=peritubular capillary.

### Quantitative histologic measures derived from segmented structures

Counts, areas, major-axis lengths, and indicators of contact with a cortex-nontissue edge were extracted directly from the 25 segmented classes without manual or computer-assisted correction. These outputs were converted into the quantitative histologic measures defined in the **Supplemental Methods** and **Supplemental Table 3**. Edge-contact indicators identified structures transected by the biopsy needle for exclusion or correction in the calculation of relevant quantitative histologic measures. Candidate measures were grouped into five chronicity domains: nephron enlargement, nephron scarring, arteriosclerosis, peritubular capillary rarefaction, and tubulointerstitial inflammation. Tubulointerstitial inflammation was retained as a chronicity domain because it may be chronic or mixed chronic and acute.

## Statistical analysis

Associations between each standardized quantitative histologic measure and death-censored kidney failure were estimated with Cox proportional hazards models separately in each cohort. Hazard ratios were expressed per 1-SD increase in histologic measure, using the SD in the native kidney biopsy cohort to provide a common scale across cohorts. Follow-up was truncated at 5 years and otherwise censored at the last clinical assessment or death. LASSO variable selection was performed in the combined clinically indicated native and allograft biopsy cohorts. The selected variables were then entered together in Cox models in the combined clinically indicated biopsy cohort and separately in each cohort to assess the direction and magnitude of associations across biopsy settings. Incremental discrimination beyond age, sex, eGFR, and proteinuria was evaluated by comparing concordance statistics. Model concordances were optimism-adjusted using bootstrap samples (2500 replicates).^24^ The exploratory Histologic CKD Score dichotomized and weighted the selected measures in the combined clinically indicated native and allograft biopsy cohorts as described in the **Supplemental Methods**.

## Sensitivity analyses

Analyses were repeated excluding patients with both clinically indicated and 5-year surveillance biopsies from the 5-year surveillance allograft biopsy cohort. As acute kidney dysfunction may have a strong impact on early prognosis after a clinically-indicated biopsy, a landmark analysis was also performed with time zero reset to 6 months after biopsy among those who had survived, were free of kidney failure, and had subsequent follow-up.

## Results

### Cohort characteristics and descriptive histology

**Table 1** summarizes baseline characteristics and kidney failure events in the three cohorts. Proteinuria was highest in the native kidney biopsy cohort. Kidney failure incidence was substantially higher in the two clinically indicated biopsy cohorts than in the 5-year surveillance allograft cohort. **Supplemental Table 4** summarizes raw structural measures and all quantitative histologic measures. The native kidney biopsy cohort had the largest mean glomerular volume, largest proximal tubules, and most severe arterial luminal stenosis. The clinically indicated allograft cohort had the most tubulointerstitial inflammation and highest proportion of ischemic glomeruli. The 5-year surveillance allograft cohort had the least nephron scarring, highest peritubular capillary count density, and least tubulointerstitial inflammation.

**Table 1.** Clinical characteristics and kidney failure outcomes in the three biopsy cohorts.

| **Characteristics** | **Native kidney biopsy cohort (N=349)** | **Kidney allograft biopsy cohorts** |  |
|  |  | **Clinically indicated biopsy (N=214)** | **5-year surveillance biopsy (N=905)** |
|---|---|---|---|
| **Demographic** |  |  |  |
| Age, years | 54 (18.6) | 49.8 (15.2) | 52.3 (13.1) |
| Male sex, n (%) | 187 (53.6%) | 110 (51.4%) | 543 (60%) |
| White race, n (%) | 291 (83.4%) | 190 (88.8%) | 829 (91.6%) |
| **Comorbidities** |  |  |  |
| <sup>a</sup>Body mass index, kg/m² | 29.6 (7.1) | 28.2 (6.2) | 28.5 (6.0) |
| Diabetes mellitus, n (%) | 95 (27.2%) | 81 (37.9%) | 378 (41.8%) |
| Hypertension, n (%) | 232 (66.5%) | 192 (89.7%) | 899 (99.3%) |
| **Transplant-related characteristics** |  |  |  |
| Time from kidney transplantation to biopsy, years | --- | 4.07 [3.28–4.84] | 5.04 [4.98–5.17] |
| HLA mismatches, n | --- | 3.6 (1.6) | 3.2 (1.8) |
| Delayed graft function, n (%) | --- | 19 (8.9%) | 43 (4.8%) |
| Prior rejection, n (%) | --- | 49 (22.9%) | 147 (16.2%) |
| BK polyomavirus nephropathy, n (%) | --- | 3 (1.4%) | 48 (5.3%) |
| <sup>b</sup>Kidney function at biopsy |  |  |  |
| eGFR, mL/min/1.73 m² | 49.5 (34.2) | 36.6 (16.1) | 52.6 (17.2) |
| <sup>c</sup>24-hour urine protein, mg/day | 2,076 [755, 4,940] | 226 [138–794] | 113 [66–218] |
| **Outcomes** |  |  |  |
| Available clinical follow-up, years | 6.0 [1.1–11.7] | 4.2 [1.7–7.5] | 8.4 [5.4–11.6] |
| Kidney failure, n (%) | 88 (25.2%) | 72 (33.6%) | 71 (7.8%) |
| Kidney failure incidence, per 100 person-years (95% CI) | 7.3 (5.8-9.0) | 9.8 (7.6-12.0) | 1.7 (1.4-2.2) |

Data are mean (SD), n (%), or median [IQR].
<sup>a</sup>Data missing in 8 patients with native kidney biopsies.
<sup>b</sup>Measurements taken at the time of the biopsy.
<sup>c</sup>Data missing in 4 patients with native kidney biopsies, 2 patients with clinically indicated allograft biopsy, and 19 patients with 5-year surveillance allograft biopsy.

### Selected multivariable measures and cross-cohort consistency

**Table 2** shows unadjusted associations of each quantitative histologic measure with kidney failure. Measures of nephron scarring, arteriosclerosis, peritubular capillary rarefaction, and tubulointerstitial inflammation were generally associated with higher risk across cohorts, whereas associations with nephron enlargement were less consistent. LASSO in the clinically indicated biopsy cohorts retained eight measures spanning all five chronicity domains (**Table 3**): mean proximal tubular area; proportions of normal and ischemic glomeruli among non-globally sclerosed glomeruli; interstitium and tubular atrophy area fraction; percentage of arterioles with hyalinosis; mean peritubular capillary area; inflammation area fraction; and inflammation foci density. Six had nominal 95% confidence intervals excluding 1.0 in the pooled unpenalized refit, whereas mean peritubular capillary area and inflammation area fraction did not. The directions of association for ischemic glomeruli and inflammation area fraction reversed relative to their unadjusted associations. Estimates refit separately in each cohort were relatively consistent (**Figure 3**). Estimates refit in analysis starting at the 6 month landmark were also relatively consistent and had a slightly higher C-statistic across cohorts (**Supplemental Table 5**). Higher inflammation foci density was associated with an increased risk of kidney failure; **Supplemental Figure 1** shows examples of histology for patients with a high versus a low inflammation foci density.

**Figure 3.**
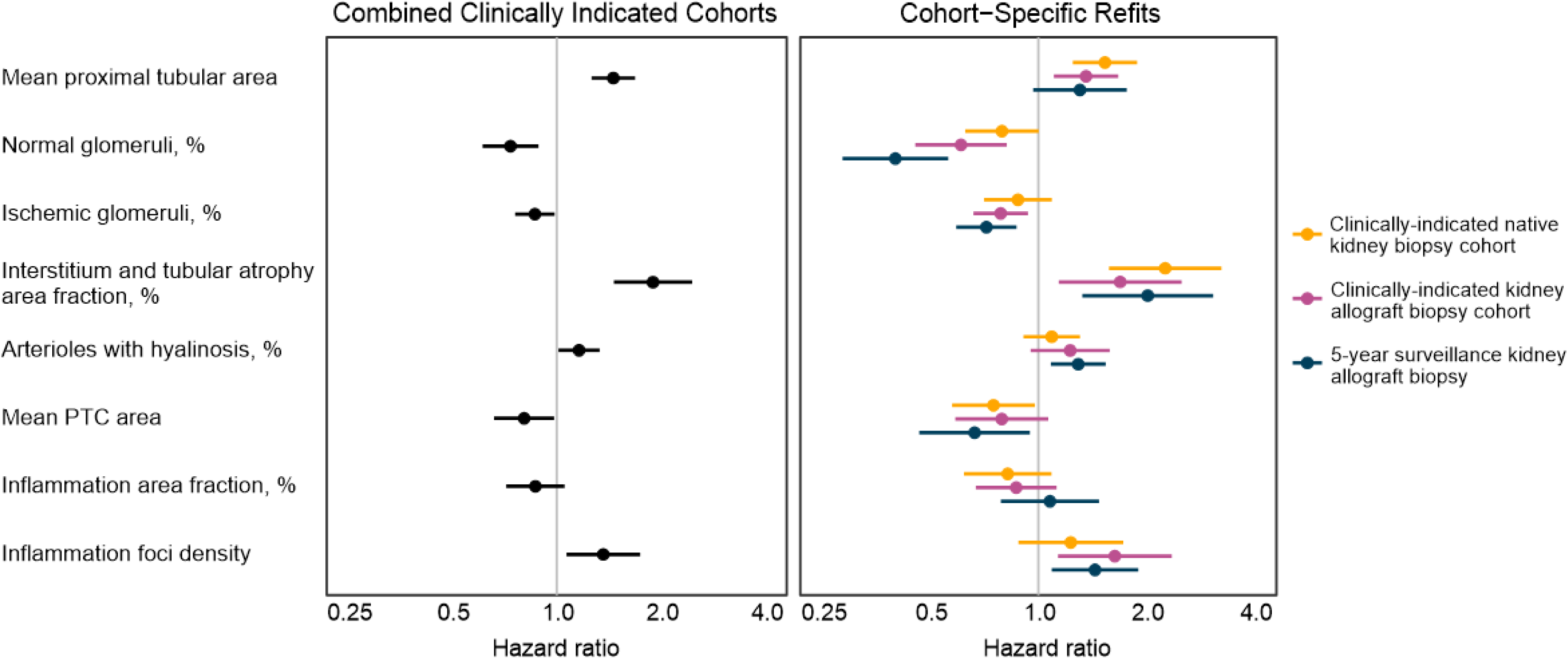
Associations of LASSO-selected quantitative histologic measures with kidney failure across biopsy cohorts. Hazard ratios and nominal 95% confidence intervals after variable selection are shown per 1-SD increase in the histologic measure, using the SD in the native kidney biopsy cohort for a common scale. The primary estimate is from the combined clinically indicated cohorts; the other panel shows cohort-specific refits used to assess consistency across biopsy settings. Normal and ischemic glomerular fractions are compositional, with other abnormal glomeruli as the omitted category.

**Table 2.** Unadjusted associations of quantitative histologic measures with kidney failure in 349 patients with a clinically indicated native kidney biopsy, 214 recipients with a clinically indicated kidney allograft biopsy, and 905 recipients with a 5-year surveillance kidney allograft biopsy.

|  | **Clinically indicated native kidney biopsy** |  | **Clinically indicated kidney allograft biopsy** |  | **5-year surveillance kidney allograft biopsy** |  |
| **Quantitative histologic measure (per 1-SD increase)** | **HR (95% CI)** | **P value** | **HR (95% CI)** | **P value** | **HR (95% CI)** | **P value** |
|---|---|---|---|---|---|---|
| **Nephron enlargement** |  |  |  |  |  |  |
| Glomerular volume | 0.91 (0.73-1.15) | 0.43 | 1.15 (0.93-1.42) | 0.21 | 0.92 (0.71-1.20) | 0.55 |
| Cortex per glomerulus | **1.17 (1.01-1.36)** | **0.04** | 1.13 (0.94-1.37) | 0.19 | **1.15 (1.00-1.32)** | **0.047** |
| Mean tubular area | 1.18 (0.97-1.42) | 0.09 | 1.12 (0.90-1.38) | 0.31 | 0.93 (0.73-1.18) | 0.55 |
| Mean proximal tubular area | 1.16 (0.96-1.41) | 0.12 | 1.13 (0.92-1.40) | 0.25 | 0.92 (0.72-1.17) | 0.49 |
| Mean distal tubular area | **1.44 (1.21-1.72)** | **<0.0001** | 1.11 (0.89-1.39) | 0.36 | 1.08 (0.86-1.36) | 0.51 |
| Nephron scarring |  |  |  |  |  |  |
| <sup>a</sup>Normal glomeruli among non-globally sclerosed glomeruli, % | **0.58 (0.48-0.70)** | **<0.0001** | **0.60 (0.49-0.75)** | **<0.0001** | **0.43 (0.36-0.50)** | **<0.0001** |
| <sup>a</sup>Ischemic glomeruli among non-globally sclerosed glomeruli, % | 1.17 (0.98-1.38) | 0.08 | 1.04 (0.84-1.30) | 0.70 | **1.35 (1.16-1.58)** | **<0.0001** |
| Global glomerulosclerosis, % | **1.71 (1.45-2.03)** | **<0.0001** | 1.21 (0.98-1.50) | 0.07 | **1.44 (1.20-1.73)** | **<0.0001** |
| Tubular atrophy area fraction, % | **1.66 (1.48-1.86)** | **<0.0001** | **1.40 (1.20-1.63)** | **<0.0001** | **1.56 (1.42-1.73)** | **<0.0001** |
| Interstitium and tubular atrophy area fraction, % | **2.21 (1.88-2.59)** | **<0.0001** | **1.71 (1.40-2.09)** | **<0.0001** | **2.22 (1.89-2.61)** | **<0.0001** |
| Tubular atrophy foci density | **1.57 (1.39-1.77)** | **<0.0001** | **1.32 (1.13-1.55)** | **0.0006** | **1.57 (1.42-1.73)** | **<0.0001** |
| Arteriosclerosis |  |  |  |  |  |  |
| Arterioles with any hyalinosis, % | **1.48 (1.28-1.71)** | **<0.0001** | **1.26 (1.02-1.55)** | **0.03** | **1.59 (1.34-1.89)** | **<0.0001** |
| Mean arteriolar hyalinosis area | **1.13 (1.02-1.25)** | **0.02** | 1.16 (0.96-1.39) | 0.12 | **1.39 (1.25-1.54)** | **<0.0001** |
| <sup>b</sup>Mean arterial luminal stenosis, % | **1.51 (1.20-1.91)** | **0.0005** | 1.05 (0.82-1.33) | 0.72 | 1.25 (1.00-1.57) | 0.06 |
| Peritubular capillary rarefaction |  |  |  |  |  |  |
| Mean peritubular capillary area | **0.71 (0.56-0.89)** | **0.003** | 0.89 (0.70-1.13) | 0.34 | **0.72 (0.56-0.93)** | **0.01** |
| Mean peritubular capillary length | **0.62 (0.50-0.78)** | **<0.0001** | **0.74 (0.57-0.95)** | **0.02** | **0.49 (0.37-0.64)** | **<0.0001** |
| Peritubular capillary count density per interstitial area | **0.37 (0.28-0.50)** | **<0.0001** | **0.51 (0.39-0.68)** | **<0.0001** | **0.32 (0.24-0.44)** | **<0.0001** |
| **Tubulointerstitial inflammation** |  |  |  |  |  |  |
| Inflammation area fraction, % | **1.49 (1.29-1.72)** | **<0.0001** | **1.24 (1.02-1.51)** | **0.03** | **1.59 (1.40-1.81)** | **<0.0001** |
| Inflammation foci density | **2.16 (1.80-2.60)** | **<0.0001** | **1.78 (1.45-2.18)** | **<0.0001** | **1.79 (1.61-1.98)** | **<0.0001** |

HR=hazard ratio; CI=confidence interval; SD=standard deviation.
<sup>a</sup>Non-globally sclerosed glomeruli were classified as normal, ischemic, or other abnormal; other abnormal was the omitted compositional category. <sup>b</sup>Arterial luminal stenosis could not be assessed in 110 native kidney biopsy patients, 39 clinically indicated allograft biopsy recipients, and 155 5-year surveillance allograft biopsy recipients.

**Table 3.** LASSO-selected multivariable Cox model for kidney failure in the combined clinically indicated biopsy cohorts and after refitting in each cohort.

|  | **Combined clinically indicated cohorts (n=563, 160 events)** |  | **Clinically indicated native kidney biopsy cohort<br>(n=349, 88 events)** |  | **Clinically indicated kidney allograft biopsy cohort<br>(n=214, 72 events)** |  | **5-year surveillance kidney allograft biopsy cohort<br>(n=905, 71 events)** |  |
| **Quantitative histologic measure (per 1-SD increase)** | **HR (95% CI)** | **P value** | **HR (95% CI)** | **P value** | **HR (95% CI)** | **P value** | **HR (95% CI)** | **P value** |
|---|---|---|---|---|---|---|---|---|
| **Nephron enlargement** |  |  |  |  |  |  |  |  |
| Mean proximal tubular area | 1.46 (1.28, 1.66) | <0.001 | 1.53 (1.26, 1.86) | <0.001 | 1.36 (1.12, 1.65) | 0.002 | 1.31 (0.98, 1.74) | 0.070 |
| Nephron scarring |  |  |  |  |  |  |  |  |
| <sup>a</sup>Normal glomeruli among non-globally sclerosed glomeruli, % | 0.74 (0.62, 0.88) | <0.001 | 0.79 (0.63, 0.99) | 0.04 | 0.61 (0.46, 0.81) | <0.001 | 0.40 (0.29, 0.56) | <0.001 |
| <sup>a</sup>Ischemic glomeruli among non-globally sclerosed glomeruli, % | 0.87 (0.77, 0.97) | 0.02 | 0.88 (0.71, 1.08) | 0.21 | 0.79 (0.67, 0.92) | 0.004 | 0.72 (0.60, 0.86) | <0.001 |
| Interstitium and tubular atrophy area fraction, % | 1.89 (1.48, 2.43) | <0.001 | 2.25 (1.59, 3.19) | <0.001 | 1.69 (1.15, 2.47) | 0.007 | 2.02 (1.34, 3.03) | <0.001 |
| Arteriosclerosis |  |  |  |  |  |  |  |  |
| Arterioles with hyalinosis, % | 1.16 (1.02, 1.31) | 0.020 | 1.09 (0.92, 1.29) | 0.32 | 1.23 (0.96, 1.56) | 0.098 | 1.29 (1.10, 1.52) | 0.002 |
| Peritubular capillary rarefaction |  |  |  |  |  |  |  |  |
| Mean peritubular capillary area | 0.79 (0.59, 1.05) | 0.11 | 0.75 (0.58, 0.97) | 0.03 | 0.81 (0.67, 0.97) | 0.02 | 0.66 (0.47, 0.94) | 0.019 |
| **Tubulointerstitial inflammation** |  |  |  |  |  |  |  |  |
| Inflammation area fraction, % | 0.87 (0.72, 1.04) | 0.13 | 0.82 (0.63, 1.08) | 0.15 | 0.87 (0.68, 1.11) | 0.26 | 1.08 (0.80, 1.46) | 0.63 |
| Inflammation foci density | 1.36 (1.08, 1.72) | 0.009 | 1.23 (0.89, 1.70) | 0.21 | 1.63 (1.15, 2.32) | 0.007 | 1.44 (1.10, 1.87) | 0.007 |
| C statistic (95% CI) | **0.789 (0.753, 0.822)** |  | **0.815 (0.771, 0.853)** |  | **0.753 (0.691, 0.806)** |  | **0.853 (0.806, 0.891)** |  |

HR=hazard ratio; CI=confidence interval; SD=standard deviation; PTC=peritubular capillary.
<sup>a</sup>Normal, ischemic, or other abnormal glomeruli are compositional categories among non-globally sclerosed glomeruli; other abnormal glomeruli are the omitted category.

### Discrimination and reproducibility

Adding the eight continuous LASSO-selected measures to age, sex, eGFR, and proteinuria increased the optimism-adjusted C statistic from 0.807 to 0.844 (p=0.002), 0.782 to 0.798 (p=0.12), and 0.842 to 0.875 (p=0.05) in the clinically indicated native, clinically indicated allograft, and 5-year surveillance allograft cohorts, respectively (**Table 4**). Fifty-one kidney transplant recipients contributed a different index biopsy to both the clinically indicated allograft cohort and the 5-year surveillance cohort. Excluding the 51 overlapping recipients from the 5-year surveillance allograft cohort resulted in similar associations with a slightly higher C-statistic (Supplemental Table 6). **Figure 4** shows adjusted restricted cubic-spline associations between each of the eight selected continuous measures and kidney failure in the combined clinically indicated cohorts.

**Figure 4.**
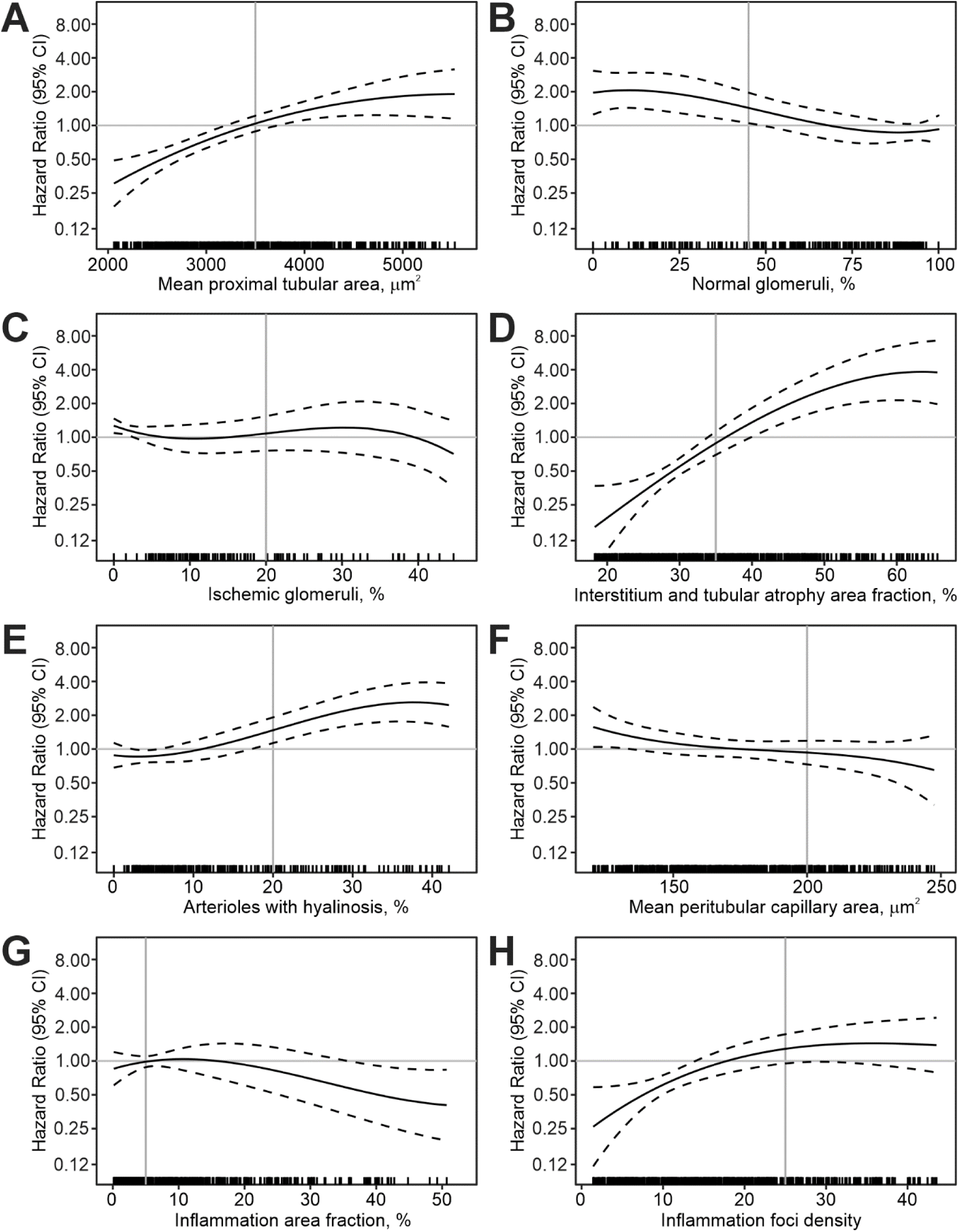
Adjusted continuous associations of the eight LASSO-selected histologic measures with kidney failure in the combined clinically indicated cohorts (n=563). Panels A-H show restricted cubic-spline hazard ratios with 95% confidence bands after adjustment for the other selected measures. Horizontal lines denote a hazard ratio of 1.0; the mean value of each measure is the reference, and vertical lines show the data-derived threshold used in the Histologic CKD Score.

**Table 4.** Discrimination of multivariable models of LASSO-selected histologic measures with and without clinical characteristics for kidney failure.

| **Risk factors** | **C-statistic / Optimism-adjusted C-statistic (95% CI)** |  |  |
|  | **Clinically indicated native kidney biopsy** | **Clinically indicated kidney allograft biopsy** | **5-year surveillance kidney allograft biopsy** |
|---|---|---|---|
| <sup>a</sup>Clinical characteristics | 0.810 / 0.807 (0.762, 0.846) | 0.783 / 0.782 (0.728, 0.828) | 0.846 / 0.842 (0.789, 0.883) |
| LASSO-selected histologic measures refit to each cohort | 0.815 / 0.805 (0.761, 0.843) | 0.753 / 0.733 (0.671, 0.786) | 0.853 / 0.845 (0.798, 0.883) |
| LASSO-selected histologic measures with clinical characteristics | 0.854 / 0.844 (0.806, 0.875) | 0.811 / 0.798 (0.747, 0.840) | 0.888 / 0.875 (0.836, 0.906) |
| Increase in C-statistic with adding LASSO-selected histologic measures to clinical characteristics | 0.043 / 0.036 (0.013, 0.068) | 0.028 / 0.016 (-0.004, 0.045) | 0.042 / 0.033 (0.00005, 0.094) |

<sup>a</sup>Clinical characteristics were age, sex, eGFR, and 24-hour urine protein excretion at biopsy.

Between-core reproducibility of the selected measures was assessed in 32 of the 5-year surveillance allograft biopsies that had two separate cores (**Table 5**).

**Table 5.** Between-core reproducibility of LASSO-selected measures in 32 5-year surveillance allograft biopsies with two separate cores.

| **Histologic measure** | **Intraclass correlation coefficient** | **Coefficient of variation** |
|---|---|---|
| Mean proximal tubular area | 0.85 | 7.9% |
| Normal glomeruli among non-globally sclerosed glomeruli, % | 0.76 | 22.1% |
| <sup>a</sup>Ischemic glomeruli among non-globally sclerosed glomeruli, % | 0.18 | 85.9% |
| Interstitium and tubular atrophy area fraction, % | 0.86 | 13.3% |
| Arterioles with hyalinosis, % | 0.66 | 57.1% |
| Mean peritubular capillary area | 0.73 | 8.2% |
| Inflammation area fraction, % | 0.42 | 88.5% |
| Inflammation foci density | 0.72 | 84.4% |
| Histologic CKD Score | 0.79 | 19.7% |

<sup>a</sup>25 of the 32 biopsy pairs had 0 ischemic glomeruli in one or both pairs. The agreement for presence of any ischemic glomeruli on the pair cores was kappa = 0.23.

### Histologic CKD score

**Supplemental Table 7** shows thresholds and points for the 21-point Histologic CKD Score and **Table 5** shows the between-core reproducibility of the Histologic CKD score. Point allocation was greatest for nephron scarring measures (11 points), followed by tubulointerstitial inflammation (4 points), proximal tubular enlargement (3 points), arteriolar hyalinosis (2 points), and small mean peritubular capillary area (1 point). The Histologic CKD score had similar discrimination versus refit continuous measures in the clinically indicated native biopsy cohort (0.820 vs 0.815) and the clinically indicated allograft biopsy cohort (0.760 vs 0.753).

**Supplemental Figure 2** shows score calibration. **Supplemental Figure 3** shows 5-year risk by score category in each cohort, and **Supplemental Figure 4** shows this analysis from the 6-month landmark. **Figure 5** shows histology of 2 patients with a clinically indicated allograft biopsy and the same Histologic CKD Score but different component profiles

**Figure 5.**
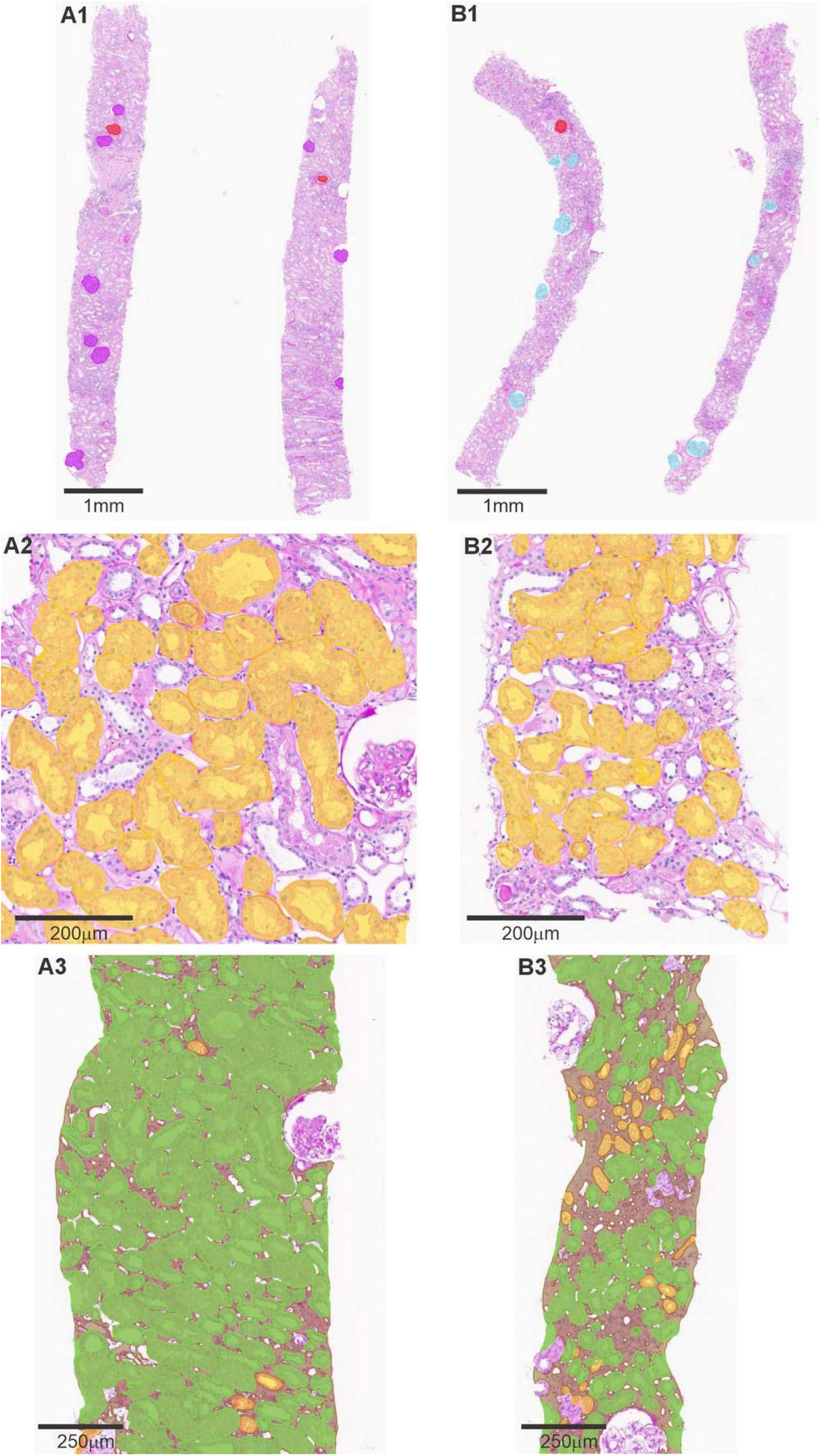
Comparison of two allograft recipients with a clinically indicated biopsy due to rising serum creatinine and proteinuria. Patient A was diagnosed with transplant glomerulopathy and patient B with mild interstitial fibrosis and tubular atrophy. Both had the same Histologic CKD Score of 9 out of 21 points but differed in the histologic contributors to their score: Patient A had 3 points from 0% normal (cyan) among normal, ischemic (red), and abnormal (purple) non-globally sclerosed glomeruli (A1) compared to Patient B who had 0 points from 90% normal glomeruli (B1). Patient A had 3 points for larger proximal tubule profiles (yellow) at a mean 4180 µm^2^ (A2) compared to 0 points for Patient B at a mean 3440 µm^2^ (B2). Excluding regions of inflammation and peritubular capillaries, Patient B had 6 points from a higher % interstitium (brown) and tubular atrophy (yellow) relative to tubules (green), interstitium, and tubular atrophy at 45% (B3) compared to 0 points for Patient A at 25% (A3). Both patients had 2 points from low % ischemic glomeruli, 1 point for small mean peritubular capillary area, 0 points for both tubulointerstitial inflammation measures, and 0 points for % arterioles with hyalinosis.

## Discussion

Three findings are central. First, a 25-class segmentation model produced interpretable quantitative measures across five chronicity domains: nephron enlargement, nephron scarring, arteriosclerosis, peritubular capillary rarefaction, and tubulointerstitial inflammation. For this study, histologic CKD was operationally defined as the reproducible patterns of chronic structural abnormalities across glomerular, vascular, microvascular, and tubulointerstitial compartments that persist beyond acute injury, occur across etiologies, and are associated with subsequent kidney failure. We used an inclusive framework because acute and chronic processes can coexist on kidney biopsy. Second, LASSO retained eight measures in the clinically indicated native and allograft biopsy cohorts; most associations were directionally consistent in 5-year surveillance allograft biopsies and remained after the 6-month landmark, indicating that prognostic information was not confined to early kidney-failure events after biopsy. Third, adding these measures to age, sex, eGFR, and proteinuria produced modest optimism-adjusted gains in discrimination. The 21-point Histologic CKD Score provided an interpretable summary of data-derived thresholds.

The study extends prior work showing that chronic histologic lesions provide prognostic information beyond clinical measures in native kidney disease and kidney allografts.^1–3, 10, 25^ It also builds on kidney image-analysis studies that segmented major tissue compartments or quantified selected lesions such as interstitium, tubular atrophy, glomerulosclerosis, and inflammation.^11–21^ Several prior AI studies have shown that automated continuous features can complement conventional visual or Banff scoring for lesion quantification and prediction of kidney outcomes.^12–15, 20, 21^ In the predecessor model, AI-derived measures from donor and nephrectomy tissue were associated with subsequent progressive CKD.^17^ The present study broadens that model to native and allograft kidney biopsies, adds peritubular capillaries and tubulointerstitial inflammation, and evaluates a common set of measures across three clinically distinct settings. The 6-month landmark analysis showed that discrimination for future kidney failure events was maintained after excluding early events.

The selected structural measures are biologically plausible markers of histologic CKD. Larger proximal tubular profiles may reflect compensatory hypertrophy in surviving nephrons exposed to increased workload.26 Increased interstitium and tubular atrophy are established markers of chronic tubulointerstitial injury and loss of functioning nephrons. Although global glomerulosclerosis was strongly associated with kidney failure in unadjusted analyses, it was not retained in the final model, likely because tubulointerstitial scarring measures captured overlapping structural injury; its exclusion by LASSO should not be interpreted as evidence of biological irrelevance. The interstitium and tubular atrophy fraction approximates percentage IFTA but may also include interstitial edema.^17^ Foci of tubulointerstitial inflammation and peritubular capillaries were excluded from this interstitial-area assessment as they were analyzed as separate compartments. Although arterial intimal thickening is often used to quantify chronic vascular injury, arteriolar hyalinosis may be more prognostically informative.^17^ Smaller peritubular capillary profiles may reflect microvascular remodeling or reduction; prior studies link peritubular capillary rarefaction with lower kidney function and progressive CKD.^18, 19, 27, 28^ Together, these measures may capture complementary dimensions of nephron loss, adaptation, and impaired oxygen delivery that are incompletely represented by eGFR and proteinuria.

Selected measures within the nephron scarring and tubulointerstitial inflammation domains require nuanced interpretation because they can reflect active as well as chronic injury. Within the nephron scarring domain, the proportions of normal, ischemic, and other abnormal glomeruli were included as indicators of progression from preserved to injured glomeruli. Among non-globally sclerosed glomeruli, a decreased fraction of normal and ischemic glomeruli necessarily means an increased fraction of other abnormal glomeruli. These other abnormal glomeruli represent a heterogeneous group of active and chronic lesions that may ultimately lead to glomerulosclerosis. The inverse coefficients for normal and ischemic fractions therefore indicate greater risk when these categories are replaced by other abnormal glomeruli, rather than a protective effect of ischemic morphology. Ischemic glomeruli were associated with risk in unadjusted analyses and are an important predictor of allograft failure.^9^ Tubulointerstitial inflammation may be acute, chronic, or mixed. The model identified inflamed regions on PAS-stained sections but did not classify inflammatory cell type or etiologic context and therefore could not distinguish acute from chronic inflammation as a renal pathologist can. We nevertheless retained inflammation within the chronicity framework because chronic inflammation commonly accompanies CKD, and the association of inflammation foci density persisted in the 5-year surveillance cohort and after the 6-month landmark. Acute or active inflammation may still contribute and result in misclassification. The combination of lower inflammation area fraction and higher inflammation foci density is consistent with numerous small inflammatory foci associated with kidney failure, whereas a larger total inflammation area fraction may reflect clinically active and potentially reversible conditions such as infection or acute rejection.

The Histologic CKD Score identified thresholds that jointly predicted risk within the clinically indicated development cohorts. Of the 21 points, 11 were assigned to nephron scarring, 4 to tubulointerstitial inflammation, 3 to proximal tubular enlargement, 2 to arteriolar hyalinosis, and 1 to peritubular capillary rarefaction. Whether these quantitative histologic phenotypes identify differential responses to kidney-protective therapies, including ACE inhibitors or angiotensin receptor blockers, SGLT2 inhibitors, or GLP-1 receptor agonists warrants testing in cohorts or trials with treatment-by-histology interactions.^26, 29–31^

Computational pathology approaches differ in the level at which image information is summarized. High-dimensional pathomics frameworks use segmentation to extract large numbers of shape, texture, and spatial features, retain their distributions, and identify morphologic phenotypes through data-derived analyses.^16, 21, 32^ In contrast, our morphometry approach used a limited set of prespecified measures directly linked to recognizable renal structures and lesions. Although individual structures were assigned to a limited number of classes, the resulting biopsy-level measures (areas, proportions, densities, and mean dimensions) were continuous. This pathology-anchored strategy favors simplicity, auditability, and biological interpretation, but may lose graded within-class changes, distributional heterogeneity, and complex spatial relationships captured by pathomics. The approaches are therefore complementary.

Strengths of this study include retraining and expanding a segmentation model on heterogeneous tissue sources, scanners, and sites; comparison with seven human annotators; direct use of unedited AI detections; a clinically-relevant kidney failure outcome; and evaluation in both native kidney and allograft settings. Limitations include the single health system for the outcome cohorts, restriction to PAS-stained sections, an internal rather than external held-out segmentation test, and potential optimism from variable selection, threshold optimization, and score construction in the same data. Low between-core reproducibility for ischemic glomeruli and tubulointerstitial inflammation indicates clinically relevant sampling variability that may attenuate associations and limit interpretation in an individual biopsy. Tubulointerstitial inflammation segmentation does not distinguish inflammatory cell type, and may reflect acute, chronic, or mixed inflammatory injury. External validation of the segmentation and prognostic models across laboratories, scanners, and patient populations is needed.

In conclusion, multiclass segmentation of PAS-stained kidney biopsy images provides interpretable quantitative measures across five chronicity domains of histologic CKD—nephron enlargement, nephron scarring, arteriosclerosis, peritubular capillary rarefaction, and tubulointerstitial inflammation. The LASSO-selected model included measures from each of the five chronicity domains, supporting their complementary prognostic contributions to the multidimensional histology of CKD.

## Disclosure

Lucas Stetzik was an employee of Aiforia Inc. Laura Barisoni reports consulting fees from Sangamo, Idorsia, Uniquire and Protalix, and participation in an advisory board of Vertex and Nephcure.

## Funding

This study was supported with funding from the National Institutes of Health, National Institute of Diabetes and Digestive and Kidney Diseases (R01 DK090358). The findings and conclusions in this report are those of the authors and do not necessarily represent the official position of the funding institutions.

## Author Contributions (CRediT)

**Conceptualization:** LB, ADR **Methodology:** AD, AFM, SKF, LS, NBL, BHS, LB, ADR **Software:** LS **Validation:** AD, SKF, MSA, MPA, FES, MLS, LB, ADR **Formal analysis:** AD, AFM, NBL, ADR **Investigation:** AD, SKF, MSA, WDP, BHS, MPA, FES, MLS, LB, MDS, ADR **Data curation:** AD, AFM, WDP, BHS, MDS, ADR **Writing – original draft:** ADR **Writing – review & editing:** AD, AFM, SKF, LS, NBL, LB, MDS, ADR **Visualization:** AD, AFM, ADR **Supervision:** ADR **Project administration:** ADR

## Data Availability Statement

The data used for the present study are from patient records. Clinical data can only be shared with a data use agreement and Mayo Clinic Institutional Review Board approval.

## Model and Code Availability Statement

The segmentation model was developed within Aiforia Create, a proprietary cloud-based platform. The trained model and platform source code are not publicly available. Detailed descriptions of the model hierarchy, training, validation, post-processing, and calculation of quantitative histologic measures are provided in the manuscript and supplement. Additional information may be available from the corresponding author upon reasonable request, subject to institutional and commercial restrictions.

## Declaration of generative AI in the manuscript preparation process

During preparation of this work, the authors used OpenAI ChatGPT to assist with language editing, manuscript organization, and literature searches. The authors reviewed and edited all output, independently verified the cited sources, and take full responsibility for the content of the manuscript.

## Notes

### Author Declarations

Mayo Clinic Institutional Review Board approved this work with a waiver of informed consent.

## References

1. Srivastava A, Palsson R, Kaze AD, et al. The prognostic value of histopathologic lesions in native kidney biopsy specimens: results from the Boston Kidney Biopsy Cohort Study. J Am Soc Nephrol. 2018;29(8):2213–2224. doi:10.1681/ASN.2017121260

2. Denic A, Bogojevic M, Mullan AF, et al. Prognostic implications of a morphometric evaluation for chronic changes on all diagnostic native kidney biopsies. J Am Soc Nephrol. 2022;33(10):1927–1941. doi:10.1681/ASN.2022030234

3. Quinn GZ, Abedini A, Liu H, et al. Renal histologic analysis provides complementary information to kidney function measurement for patients with early diabetic or hypertensive disease. J Am Soc Nephrol. 2021;32(11):2863–2876. doi:10.1681/ASN.2021010044

4. Sethi S, D’Agati VD, Nast CC, et al. A proposal for standardized grading of chronic changes in native kidney biopsy specimens. Kidney Int. 2017;91(4):787–789. doi:10.1016/j.kint.2017.01.002

5. Ozluk Y, Blanco PL, Mengel M, et al. Superiority of virtual microscopy versus light microscopy in transplantation pathology. Clin Transplant. 2012;26(2):336–344. doi:10.1111/j.1399-0012.2011.01506.x

6. Huang SC, Lin YJ, Wen MC, et al. Unsatisfactory reproducibility of interstitial inflammation scoring in allograft kidney biopsy. Sci Rep. 2023;13(1):7095. doi:10.1038/s41598-023-33908-3

7. Garimella PS, Katz R, Waikar SS, et al. Kidney tubulointerstitial fibrosis and tubular secretion. Am J Kidney Dis. 2022;79(5):709–716. doi:10.1053/j.ajkd.2021.08.015

8. Asghar MS, Denic A, Rule AD. Morphometric analysis of chronicity on kidney biopsy: a useful prognostic exercise. Clin Kidney J. 2024;17(2):sfad226. doi:10.1093/ckj/sfad226

9. Denic A, Rule AD, Park WD, et al. IFTA foci density: an unrecognized highly prognostic measurement of fibrosis in kidney transplant biopsies. Kidney360. 2024;5(9):1341–1349. doi:10.34067/KID.0000000000000514

10. Denic A, Bogojevic M, Subramani R, et al. Changes in glomerular volume, sclerosis, and ischemia at 5 years after kidney transplantation: incidence and correlation with late graft failure. J Am Soc Nephrol. 2023;34(2):346–358. doi:10.1681/ASN.2022040418

11. Barisoni L, Lafata KJ, Hewitt SM, et al. Digital pathology and computational image analysis in nephropathology. Nat Rev Nephrol. 2020;16(11):669–685. doi:10.1038/s41581-020-0321-6

12. Hermsen M, de Bel T, den Boer M, et al. Deep learning-based histopathologic assessment of kidney tissue. J Am Soc Nephrol. 2019;30(10):1968–1979. doi:10.1681/ASN.2019020144

13. Ginley B, Jen KY, Han SS, et al. Automated computational detection of interstitial fibrosis, tubular atrophy, and glomerulosclerosis. J Am Soc Nephrol. 2021;32(4):837–850. doi:10.1681/ASN.2020050652

14. Yi Z, Salem F, Menon MC, et al. Deep learning identified pathological abnormalities predictive of graft loss in kidney transplant biopsies. Kidney Int. 2022;101(2):288–298. doi:10.1016/j.kint.2021.09.028

15. Kers J, Bülow RD, Klinkhammer BM, et al. Deep learning-based classification of kidney transplant pathology: a retrospective, multicentre, proof-of-concept study. Lancet Digit Health. 2022;4(1):e18–e26. doi:10.1016/S2589-7500(21)00211-9

16. Hölscher DL, Bouteldja N, Joodaki M, et al. Next-generation morphometry for pathomics-data mining in histopathology. Nat Commun. 2023;14(1):470. doi:10.1038/s41467-023-36173-0

17. Denic A, Asghar MS, Stetzik L, et al. Chronic changes on kidney histology by a multiclass artificial intelligence model. Kidney Int Rep. 2025;10(8):2668–2679. doi:10.1016/j.ekir.2025.05.035

18. Chen Y, Zee J, Janowczyk AR, et al. Clinical relevance of computationally derived attributes of peritubular capillaries from kidney biopsies. Kidney360. 2023;4(5):648–658. doi:10.34067/KID.0000000000000116

19. Jagtap JM, Denic A, Chen Y, et al. Association of histological features of cortical and medullary peritubular capillaries with progressive CKD. Am J Kidney Dis. 2026;88(5):752–761.e1. doi:10.1053/j.ajkd.2026.05.010

20. Hermsen M, Ciompi F, Adefidipe A, et al. Convolutional neural networks for the evaluation of chronic and inflammatory lesions in kidney transplant biopsies. Am J Pathol. 2022;192(10):1418–1432. doi:10.1016/j.ajpath.2022.06.009

21. Sarder P, Denic A, Smith BH, et al. Pathomic analysis of 5-year surveillance biopsies as predictors of kidney allograft loss. Am J Transplant. 2026;26(10):2345–2355. doi:10.1016/j.ajt.2026.05.727

22. Inker LA, Eneanya ND, Coresh J, et al. New creatinine- and cystatin C-based equations to estimate GFR without race. N Engl J Med. 2021;385(19):1737–1749. doi:10.1056/NEJMoa2102953

23. Wilson DM, Anderson RL. Protein-osmolality ratio for the quantitative assessment of proteinuria from a random urinalysis sample. Am J Clin Pathol. 1993;100(4):419–424. doi:10.1093/ajcp/100.4.419

24. Harrell FE Jr, Lee KL, Mark DB. Multivariable prognostic models: issues in developing models, evaluating assumptions and adequacy, and measuring and reducing errors. Stat Med. 1996;15(4):361–387. doi:10.1002/(SICI)1097-0258(19960229)15:4<361::AID-SIM168>3.0.CO;2-4

25. Vaulet T, Divard G, Thaunat O, et al. Data-driven chronic allograft phenotypes: a novel and validated complement for histologic assessment of kidney transplant biopsies. J Am Soc Nephrol. 2022;33(11):2026–2039. doi:10.1681/ASN.2022030290

26. Luyckx VA, Rule AD, Tuttle KR, et al. Nephron overload as a therapeutic target to maximize kidney lifespan. Nat Rev Nephrol. 2022;18(3):171–183. doi:10.1038/s41581-021-00510-7

27. Steegh FMEG, Gelens MACJ, Nieman FHM, et al. Early loss of peritubular capillaries after kidney transplantation. J Am Soc Nephrol. 2011;22(6):1024–1029. doi:10.1681/ASN.2010050531

28. Babickova J, Klinkhammer BM, Buhl EM, et al. Regardless of etiology, progressive renal disease causes ultrastructural and functional alterations of peritubular capillaries. Kidney Int. 2017;91(1):70–85. doi:10.1016/j.kint.2016.07.038

29. Panchapakesan U, Pegg K, Gross S, et al. Effects of SGLT2 inhibition in human kidney proximal tubular cells—renoprotection in diabetic nephropathy? PLoS One. 2013;8(2):e54442. doi:10.1371/journal.pone.0054442

30. Heerspink HJL, Perco P, Mulder S, et al. Canagliflozin reduces inflammation and fibrosis biomarkers: a potential mechanism of action for beneficial effects of SGLT2 inhibitors in diabetic kidney disease. Diabetologia. 2019;62(7):1154–1166. doi:10.1007/s00125-019-4859-4

31. Fujita H, Morii T, Fujishima H, et al. The protective roles of GLP-1R signaling in diabetic nephropathy: possible mechanism and therapeutic potential. Kidney Int. 2014;85(3):579–589. doi:10.1038/ki.2013.427

32. Chen Y, Wang B, Demeke D, et al. Clinical relevance of computational pathology analysis of interplay between kidney microvasculature and interstitial microenvironment. Clin J Am Soc Nephrol. 2025;20(2):239–255. doi:10.2215/CJN.0000000597

