## Supplement for "AI-derived quantitative histologic measures of CKD are associated with kidney failure across native and allograft kidney biopsy cohorts"

**Supplemental Methods**

**AI model dataset**

To retrain and expand the prior segmentation model, we assembled 434 periodic acid-Schiff (PAS)-stained whole-slide images from kidney tissue acquired at 200x or 400x nominal magnification at Mayo Clinic sites in Minnesota, Arizona, and Florida using multiple scanners (**Supplemental Table 1**). HistoQC was used to identify and exclude severe image artifacts.^1^ The image dataset included the 94 living-donor needle biopsies and 99 non-neoplastic nephrectomy wedge sections used for the prior model,^2^ 7 additional non-neoplastic nephrectomy sections with faded PAS staining, 29 clinically indicated native kidney biopsies from a prior study,^3^ 92 clinically indicated kidney allograft biopsies selected specifically for model development to represent a broad range of Banff scores and histologic abnormalities, including inflammation, 44 consecutive kidney histology images from an archival registry for the Minnesota clinical practice before digital-pathology workflows (scanned in 2024), and consecutive images from clinical digital-pathology workflows in Minnesota (n=49), Arizona (n=10), and Florida (n=10) scanned in 2023-2024. The kidney histology images used to develop the AI model did not overlap with the outcome cohorts.

**Iterative model training**

The model was developed in Aiforia Create (Aiforia Technologies, Helsinki, Finland), a cloud-based supervised deep-learning platform. An experienced morphometrist and trained research staff created class annotations under renal-pathologist guidance and quality control. Training was iterative: after each model fit, false-positive detections were annotated as negative examples and false-negative structures were added as positive examples. This process was repeated across tissue sources and staining variation until detection performance was judged adequate for validation. For example, tubular casts misclassified as globally sclerosed glomeruli were added as negative examples, whereas missed small obsolescent glomeruli were added as positive examples of globally sclerosed glomeruli.

**AI model training strategy and class hierarchy**

The revised hierarchy contained 25 nested structural classes (**Figure 2**) trained with 50,835 annotations. The tissue class captured renal parenchyma while excluding internal tears. Tissue was separated into cortex and medulla; nephrectomy wedge sections provided clear corticomedullary transitions for training. Cortex was then partitioned into arteries and arterioles, atrophic tubules, and remaining cortex.

Arteries and arterioles were subdivided into arterial lumen, intimal thickening, and arteriolar hyalinosis. Arterial lumen was trained in arteries but not arterioles, allowing lumen detection to distinguish arteries from arterioles. Intimal thickening was annotated only when present, and hyalinosis only within arterioles. Mature atrophic tubules were segmented as individual profiles; tubules with isolated basement-membrane thickening were not classified as atrophic. Remaining cortex was divided into glomeruli and tubulointerstitium. Glomeruli were subdivided into non-globally sclerosed glomeruli or globally sclerosed glomeruli or empty capsules; non-globally sclerosed glomeruli were further classified as normal, ischemic, or other abnormal.

The tubulointerstitium was subdivided into peritubular capillaries and tubulointerstitium excluding peritubular capillaries. Peritubular capillaries were defined as capillary profiles with visible open lumens between tubules on the PAS-stained sections. The remaining tubulointerstitium was divided into regions with and without inflammation. Within noninflamed tubulointerstitium, tubules were segmented and classified as proximal or distal when possible. Indeterminate tubular profiles, venules, and lymphatics were not assigned to the proximal or distal subclasses and were not used in those subclass-specific analyses. The tubulointerstitial inflammation class did not distinguish acute from chronic inflammation.

Visual inspection during iterative training informed the minimum area thresholds required for segmentations of several structural classes: 1) 500µm^2^ for arteries and arterioles, atrophic tubules, and tubules; 2) 2000µm^2^ for glomeruli and tubulointerstitium; 3) 100µm^2^ for tubulointerstitium with inflammation, arterial lumen, and intimal thickening; 4) 30µm^2^ for arteriolar hyalinosis, and 5) 10µm^2^ for peritubular capillaries. We applied these thresholds during post-processing, after applying the segmentation model to images.

**Validation of the AI model**

An internal held-out test set comprised 10 whole-slide images from Mayo Clinic Minnesota (5 native kidney and 5 allograft biopsies; 5 images from each of 2 different scanners). Seven annotators with kidney-histology expertise, including four renal pathologists, annotated predefined validation regions across the 25 classes. For each class, AI-human and interhuman comparisons included false-positive and false-negative fractions, precision, sensitivity, and F1 score. Precision was the proportion of model detections overlapping a reference annotation; sensitivity was the proportion of annotated objects or area detected by the model; and F1 was their harmonic mean. The F1 ratio was defined as F1AI-human/F1human-human. Noninferiority was tested against a prespecified margin of 0.90 (H0: ratio <=0.90; H1: ratio >0.90). A significant result (p≤0.05) indicated that AI-human agreement was not inferior to interhuman agreement by more than the prespecified margin. **Supplemental Table 2** reports class-specific results.

**Quantitative histologic measures from AI detections**
The final model was applied to PAS-stained whole-slide images from 349 native kidney biopsy patients, 214 recipients with clinically indicated allograft biopsies, and 905 recipients with 5-year surveillance allograft biopsies. Processing required approximately 5–12 minutes per image depending on cloud-server load. No detections were manually reviewed or corrected. For each class, Aiforia produced counts and areas for noncontiguous objects. Structures touching a cortex–nontissue boundary were separately identified to account for profiles bisected by the biopsy needle while effectively excluding kidney-capsule (classified as tissue but not as cortex) and corticomedullary boundaries. Edge-bisected non-globally sclerosed glomeruli and empty glomerular capsules were counted as 0.675 profiles,^4^ and edge-bisected atrophic tubules as 0.5 profiles.^5^ To reduce double-counting of arteriolar hyalinosis lesions within the same arteriole, lesions <500 µm apart were treated as a single lesion for counting.

These outputs were converted into the quantitative histologic measures defined in **Supplemental Table 3**. Glomerular volume and cortex per glomerulus (the inverse of volumetric glomerular density) were estimated from non-globally sclerosed glomerular profiles using Weibel–Gomez stereology.^6^ Global glomerulosclerosis was the number of globally sclerosed glomeruli divided by all glomeruli. Mean proximal and distal tubular areas were calculated from their respective subclass areas divided by profile count. Interstitial area was derived from noninflamed tubulointerstitium after subtracting tubules. The interstitial area was not assumed to be fibrosis as it could also reflect edema. Tubular atrophy area fraction and foci density used total atrophic plus nonatrophic tubular area as the denominator. Interstitium and tubular atrophy area fraction used the combined interstitium and atrophic-tubule area divided by the corresponding tubulointerstitial area. Arterioles were artery/arteriole profiles without an arterial-lumen sublayer. Arteriolar hyalinosis measures were the proportion of arterioles with any hyalinosis and total hyalinosis area divided by hyalinosis lesion count; biopsies without detected hyalinosis were assigned a mean lesion area of zero. For each artery, arterial luminal stenosis was estimated as intimal area divided by intimal plus luminal area among non-edge-bisected arterial profiles >7,850 µm², corresponding to an approximate diameter >100 µm.^7,8^ Arteries with no intimal thickening detected were assigned 0% stenosis. The mean arterial luminal stenosis was then calculated across the individual arteries.

**Development of the Histologic CKD Score**

A Histologic CKD Score was developed to summarize data-derived risk thresholds and conditional point weights for the selected histologic measures. The score was developed in the combined clinically indicated native and allograft biopsy cohorts using 10-times repeated 5-fold cross-validation. Measures selected by LASSO were retained as candidate score components. Within each training fold, candidate dichotomization thresholds spanning the 10th-90th percentiles were evaluated by grid search in multivariable Cox models, and concordance was assessed in the held-out fold. The final threshold for each measure was the mean of the selected thresholds across resampling iterations. A LASSO-penalized Cox model was then fit with the binary components in the full development dataset after cutoffs had been determined. Model coefficients were multiplied by 5 and rounded to assign integer points, which were summed to form the 21-point score.

**Supplemental Tables**

**Supplemental Table 1**. Sources of PAS-stained kidney histology whole-slide images used for model development.

| **Source population and specimen type** | **Scanner magnification** | **Images, n** |
| --- | --- | --- |
| Living kidney donor implantation biopsies | 200x | 94 |
| Non-neoplastic wedge sections from radical nephrectomy specimens | 200x | 99 |
| Additional non-neoplastic wedge sections with faded PAS staining | 200x | 7 |
| Clinically indicated native kidney biopsies | 200x | 29 |
| Clinically indicated kidney allograft biopsies | 200x | 92 |
| ^a^Archival kidney histology images from clinical practice, Mayo Clinic Minnesota | 400x | 44 |
| ^b^Digital-pathology images from clinical practice, Mayo Clinic Minnesota | 400x | 49 |
| Digital-pathology images from clinical practice, Mayo Clinic Florida | 400x | 10 |
| Digital-pathology images from clinical practice, Mayo Clinic Arizona | 400x | 10 |
| **Total** |  | **434** |

Shading identifies images used to train the previously reported model.^2^

^a^Pramana SpectraHT‑4 scanners for archival Tissue Registry slides.

^b^Leica Aperio GT450 scanners for real‑time clinical slide scanning beginning in 2020.

**Supplemental Table 2.** Class-specific validation results for the AI model versus seven human annotators and for interhuman comparisons.

| **Class** | **Comparison** | **False positive, %** | **False negative, %** | **Precision, %** | **Sensitivity, %** | **F1 score, %** | **F1 score ratio (P value for noninferiority)** |
| --- | --- | --- | --- | --- | --- | --- | --- |
| Tissue | AI vs human | 0.3 | 0.04 | 97 | 100 | 98 | 1.01 |
|  | Human vs human | 0.1 | 0.3 | 99 | 97 | 98 | (<0.001) |
| Cortex | AI vs human | 2 | 0.5 | 85 | 97 | 90 | 1.01 |
|  | Human vs human | 0.6 | 1 | 92 | 85 | 88 | (< 0.001) |
| Atrophic tubules | AI vs human | 2 | 1 | 87 | 88 | 87 | 1.00 |
|  | Human vs human | 2 | 1 | 84 | 90 | 87 | (< 0.001) |
| Cortex excluding arteries and atrophic tubules | AI vs human | 0.1 | 0.1 | 98 | 98 | 98 | 1.00 |
|  | Human vs human | 0.09 | 0.1 | 99 | 98 | 98 | (< 0.001) |
| Tubulointerstitium | AI vs human | 0.1 | 0.2 | 99 | 98 | 98 | 1.00 |
|  | Human vs human | 0.09 | 0.1 | 99 | 99 | 99 | (< 0.001) |
| Peritubular capillaries | AI vs human | 0.8 | 3 | 90 | 64 | 75 | 0.99 |
|  | Human vs human | 3 | 2 | 76 | 75 | 75 | (< 0.001) |
| Tubulointerstitium excluding PTCs | AI vs human | 0.2 | 0.05 | 98 | 99 | 99 | 1.00 |
|  | Human vs human | 0.1 | 0.1 | 99 | 99 | 99 | (< 0.001) |
| Tubulointerstitium without inflammation | AI vs human | 0.03 | 0.2 | 79 | 97 | 87 | 1.02 |
|  | Human vs human | 0.02 | 2 | 100 | 74 | 85 | (< 0.001) |
| Tubules | AI vs human | 0.4 | 0.4 | 96 | 96 | 96 | 1.01 |
|  | Human vs human | 0.5 | 0.5 | 95 | 94 | 95 | (< 0.001) |
| Distal tubule | AI vs human | 19 | 13 | 83 | 87 | 85 | 1.18 |
|  | Human vs human | 30 | 26 | 72 | 72 | 72 | (<0.001) |
| Proximal tubule | AI vs human | 9 | 8 | 91 | 92 | 92 | 1.01 |
|  | Human vs human | 10 | 9 | 91 | 91 | 91 | (0.007) |
| Tubulointerstitial inflammation | AI vs human | 2 | 0.3 | 59 | 95 | 73 | 0.91 |
|  | Human vs human | 0.5 | 2 | 91 | 71 | 80 | (0.005) |
| Glomeruli | AI vs human | 0.5 | 0.5 | 95 | 96 | 96 | 1.00 |
|  | Human vs human | 0.6 | 0.4 | 94 | 96 | 95 | (< 0.001) |
| Non-globally sclerosed glomeruli | AI vs human | 0.3 | 0.4 | 84 | 95 | 89 | 1.11 |
|  | Human vs human | 0.6 | 2 | 91 | 72 | 80 | (< 0.001) |
| Normal glomeruli | AI vs human | 0 | 14 | 81 | 86 | 83 | 1.10 |
|  | Human vs human | 12 | 9 | 67 | 88 | 76 | (< 0.001) |
| Ischemic glomeruli | AI vs human | 0 | 7 | 66 | 93 | 77 | 1.27 |
|  | Human vs human | 7 | 20 | 54 | 70 | 61 | (< 0.001) |
| Other abnormal glomeruli | AI vs human | 0 | 14 | 54 | 86 | 66 | 1.06 |
|  | Human vs human | 9 | 30 | 64 | 60 | 62 | (0.003) |
| Globally sclerosed glomeruli or empty capsule | AI vs human | 0.2 | 0.4 | 85 | 93 | 89 | 1.08 |
|  | Human vs human | 0.3 | 2 | 95 | 72 | 82 | (< 0.001) |
| Globally sclerosed glomeruli | AI vs human | 3 | 3 | 85 | 97 | 91 | 1.12 |
|  | Human vs human | 5 | 9 | 73 | 90 | 81 | (< 0.001) |
| Empty capsule | AI vs human | 0 | 1 | 84 | 99 | 91 | 1.12 |
|  | Human vs human | 3 | 7 | 74 | 91 | 82 | < 0.001 |
| Arteries and arterioles | AI vs human | 0.8 | 1 | 84 | 87 | 86 | 0.94 |
|  | Human vs human | 1 | 0.6 | 91 | 92 | 91 | (< 0.001) |
| Arteriolar hyalinosis | AI vs human | 2 | 3 | 76 | 57 | 65 | 0.92 |
|  | Human vs human | 3 | 2 | 69 | 73 | 71 | (0.05) |
| Intimal thickening | AI vs human | 5 | 3 | 47 | 63 | 54 | 0.91 |
|  | Human vs human | 9 | 2 | 56 | 98 | 59 | (0.46) |
| Arterial lumen | AI vs human | 0.4 | 0.2 | 95 | 97 | 97 | 1.01 |
|  | Human vs human | 0.4 | 0.4 | 96 | 96 | 98 | (< 0.001) |
| Medulla | AI vs human | 1 | 4 | 79 | 59 | 68 | 0.87 |
|  | Human vs human | 3 | 2 | 75 | 81 | 78 | (0.83) |

**Supplemental Table 3.** Calculation of quantitative histologic measures from AI detections.

| **Measure** | **Definition** |
| --- | --- |
| **Nephron enlargement** | |
| Glomerular volume | Calculated from NSG tuft profiles using Weibel-Gomez formula.^6^ |
| Cortex per glomerulus | Reciprocal of the 3-dimensional glomerular density calculated from NSG tuft profiles and cortex area using Weibel-Gomez formula.^6^ NSG profiles adjacent to edge counted as 0.675 profiles.^4^ |
| Mean tubular area | The mean area of all non-atrophic tubular profiles (proximal and distal combined). |
| Mean proximal tubular area | The mean area of all non-atrophic proximal tubular profiles. |
| Mean distal tubular area | The mean area of all non-atrophic distal tubular profiles. |
| **Nephron scarring** | |
| Normal glomeruli among NSG, % | Normal glomerular profiles divided by all NSG profiles (normal + ischemic + other abnormal); edge-bisected NSG profiles were counted as 0.675.^4^ |
| Ischemic glomeruli among NSG, % | Ischemic glomerular profiles divided by all NSG profiles. |
| Global glomerulosclerosis, % | GSG profiles divided by all glomerular profiles (NSG + GSG); edge-bisected NSG profiles were counted as 0.675. |
| Tubular atrophy area fraction, % | Atrophic tubular area divided by total tubular area (atrophic + nonatrophic). |
| Interstitium and tubular atrophy area fraction, % | Combined interstitial and atrophic-tubule area divided by the corresponding tubulointerstitial area that excluded PTCs and tubulointerstitial inflammation. |
| Tubular atrophy foci density | Atrophic tubule count divided by total tubular area; edge-bisected atrophic tubules were counted as 0.5. |
| **Arteriosclerosis** | |
| Arterioles with any hyalinosis, % | Arterioles with detected hyalinosis divided by all detected arterioles. |
| Mean arteriolar hyalinosis area | Total arteriolar hyalinosis lesion area divided by the number of lesions; biopsies without lesions were assigned zero. |
| Mean arterial luminal stenosis, % | Mean intimal area divided by intimal plus luminal area across eligible arterial profiles. |
| **Peritubular capillary rarefaction** | |
| Mean PTC area | The mean area of peritubular capillary profiles. |
| Mean PTC major-axis length | The mean major axis length of peritubular capillary profiles. |
| PTC count density per interstitial area | PTC profile count divided by interstitial area. |
| **Tubulointerstitial inflammation** | |
| Inflammation area fraction, % | Tubulointerstitial inflammation area divided by total tubulointerstitial area. |
| Inflammation foci density | Discrete inflammation foci divided by total tubulointerstitial area. |

NSG=non-globally sclerosed glomerulus; GSG=globally sclerosed glomerulus; PTC=peritubular capillary.

**Supplemental Table 4**. Selected structural outputs and quantitative histologic measures by cohort.

|  | **Native kidney biopsy cohort (n=349)** | **Kidney allograft biopsy cohorts** | |
| --- | --- | --- | --- |
| **Histologic measure** |  | **Clinically indicated biopsy (n=214)** | **5-year surveillance biopsy (n=905)** |
|  | **Mean (SD)** | **Mean (SD)** | **Mean (SD)** |
| **Raw structural measures** |  |  |  |
| Cortex area, mm² | 5.3 (3.2) | 7.0 (2.9) | 7.0 (3.0) |
| Number of normal glomeruli | 6.4 (6.2) | 7.7 (5.7) | 10.6 (6.7) |
| Number of abnormal glomeruli | 2.2 (3.2) | 2.7 (3.7) | 1.5 (2.6) |
| Number of ischemic glomeruli | 0.4 (1.0) | 1.5 (2.4) | 0.8 (1.5) |
| Number of globally sclerosed glomeruli | 2.2 (3.7) | 2.6 (3.9) | 2.2 (3.5) |
| Number of proximal tubules | 351 (256) | 436 (246) | 541 (270) |
| Number of distal tubules | 146 (108) | 195 (114) | 220 (120) |
| Number of atrophic tubules | 82.7 (131) | 126 (113) | 53.8 (71.7) |
| Number of peritubular capillaries | 1,522 (850) | 2,190 (958) | 2,295 (1019) |
| Number of arteries | 2.8 (2.4) | 3.8 (2.6) | 3.9 (2.8) |
| Number of arterioles | 18.9 (14.5) | 29.7 (18.5) | 25.0 (14.1) |
| **Nephron enlargement** |  |  |  |
| Glomerular volume, mm³ | 0.0038 (0.0023) | 0.0030 (0.0014) | 0.0033 (0.0015) |
| Cortex per glomerulus, mm³ | 0.17 (0.18) | 0.17 (0.29) | 0.12 (0.09) |
| Mean tubular area, µm² | 3,045 (752) | 3,213 (735) | 3,035 (660) |
| Mean proximal tubular area, µm² | 3,339 (896) | 3,596 (897) | 3,356 (797) |
| Mean distal tubular area, µm² | 2,353 (576) | 2,365 (560) | 2,272 (477) |
| **Nephron scarring** |  |  |  |
| Normal glomeruli among non-globally sclerosed glomeruli, % | 69.6 (33.2) | 66.1 (30.2) | 81.9 (21.4) |
| Ischemic glomeruli among non-globally sclerosed glomeruli, % | 3.8 (9.5) | 11.8 (15.6) | 6.4 (11.8) |
| Global glomerulosclerosis, % | 18.7 (23.1) | 16.5 (19.0) | 13.4 (16.0) |
| Tubular atrophy area fraction, % | 7.1 (10.7) | 8.0 (8.5) | 2.9 (4.5) |
| Interstitium and tubular atrophy area fraction, % | 36.4 (12.7) | 36.5 (11.8) | 28.1 (8.9) |
| Tubular atrophy foci density, /mm² | 34.4 (48.1) | 43.2 (42.8) | 15.4 (21.4) |
| **Arteriosclerosis** |  |  |  |
| Arterioles with hyalinosis, % | 9.3 (12.5) | 14.1 (12.3) | 15.9 (14.3) |
| Mean arteriolar hyalinosis area, µm² | 34.7 (87.7) | 48.5 (67.9) | 62.9 (97.7) |
| ^a^Mean arterial luminal stenosis, % | 20.7 (22.2) | 15.3 (20.3) | 14.7 (18.2) |
| **Peritubular capillary rarefaction** |  |  |  |
| Mean PTC area, µm² | 178 (35.5) | 170 (30.1) | 175 (30.1) |
| Mean PTC major-axis length, µm | 22 (3.0) | 20.8 (2.4) | 21.8 (2.4) |
| PTC count density per interstitial area, /mm² | 1,087 (494) | 1,097 (446) | 1,474 (490) |
| **Tubulointerstitial inflammation** |  |  |  |
| Inflammation area fraction, % | 9.2 (11.6) | 13.7 (15.1) | 5.7 (8.6) |
| Inflammation foci density, /mm² | 17.8 (12.1) | 17.9 (10.3) | 10.7 (9.1) |

SD=standard deviation; GSG=globally sclerosed glomerulus; PTC=peritubular capillary.

**^a^**Arterial luminal stenosis was unavailable in 110 native kidney biopsy patients, 39 clinically indicated allograft biopsy recipients, and 155 5-year surveillance allograft biopsy recipients.

**Supplemental Table 5.** LASSO-selected multivariable Cox model for kidney failure from the 6-month landmark in the combined clinically-indicated biopsy cohorts and after refitting in each cohort.

|  | **Combined clinically-indicated cohorts**  **(n=484, 101 events)** | | **Clinically-indicated native kidney biopsy cohort (n=292, 45 events)** | | **Clinically-indicated kidney allograft biopsy cohort (n=192, 56 events)** | | **5-year surveillance kidney allograft biopsy cohort (n=846, 56 events)** | |
| --- | --- | --- | --- | --- | --- | --- | --- | --- |
| **Quantitative histologic measure (per 1-SD increase)** | **HR (95% CI)** | **P value** | **HR (95% CI)** | **P value** | **HR (95% CI)** | **P value** | **HR (95% CI)** | **P value** |
| **Nephron enlargement** |  |  |  |  |  |  |  |  |
| Mean proximal tubular area | 1.58 (1.35, 1.85) | <0.001 | 1.88 (1.46, 2.44) | <0.001 | 1.34 (1.08, 1.67) | 0.008 | 1.26 (0.90, 1.76) | 0.18 |
| Nephron scarring |  |  |  |  |  |  |  |  |
| ^a^Normal glomeruli among non-globally sclerosed glomeruli, % | 0.72 (0.57, 0.90) | 0.004 | 0.81 (0.59, 1.12) | 0.20 | 0.57 (0.41, 0.79) | <0.001 | 0.35 (0.24, 0.51) | <0.001 |
| ^a^Ischemic glomeruli among non-globally sclerosed glomeruli, % | 0.92 (0.80, 1.06) | 0.25 | 0.83 (0.60, 1.15) | 0.27 | 0.84 (0.70, 1.00) | 0.054 | 0.72 (0.59, 0.88) | 0.002 |
| Interstitium and tubular atrophy area fraction, % | 1.70 (1.23, 2.34) | 0.001 | 2.08 (1.27, 3.41) | 0.004 | 1.66 (1.07, 2.59) | 0.024 | 1.67 (1.03, 2.72) | 0.039 |
| Arteriosclerosis |  |  |  |  |  |  |  |  |
| Arterioles with hyalinosis, % | 1.28 (1.10, 1.49) | 0.001 | 1.32 (1.06, 1.64) | 0.013 | 1.22 (0.93, 1.61) | 0.15 | 1.33 (1.12, 1.58) | 0.001 |
| **Peritubular capillary rarefaction** |  |  |  |  |  |  |  |  |
| Mean peritubular capillary area | 0.83 (0.66, 1.04) | 0.11 | 0.70 (0.48, 1.01) | 0.058 | 0.80 (0.58, 1.10) | 0.17 | 0.68 (0.46, 1.00) | 0.048 |
| **Tubulointerstitial inflammation** |  |  |  |  |  |  |  |  |
| Inflammation area fraction, % | 0.80 (0.62, 1.03) | 0.084 | 0.69 (0.44, 1.08) | 0.11 | 0.76 (0.56, 1.03) | 0.077 | 1.16 (0.82, 1.63) | 0.41 |
| Inflammation foci density | 1.66 (1.22, 2.26) | 0.001 | 1.76 (1.09, 2.83) | 0.020 | 1.73 (1.12, 2.67) | 0.013 | 1.51 (1.13, 2.03) | 0.005 |
| C statistic (95% CI) | **0.802 (0.760, 0.839)** | | **0.838 (0.774, 0.887)** | | **0.761 (0.693, 0.818)** | | **0.865 (0.814, 0.904)** | |

HR=hazard ratio; CI=confidence interval; SD=standard deviation; PTC=peritubular capillary.

^a^Normal, ischemic, or other abnormal glomeruli are compositional categories among non-globally sclerosed glomeruli; other abnormal glomeruli are the omitted category.

**Supplemental Table 6.** LASSO-selected multivariable Cox model for kidney failure refit in the 5-year surveillance allograft cohort without and with exclusion of 51 overlapping recipients who also contributed to the clinically indicated allograft cohort.

|  | **5-year surveillance kidney allograft biopsy cohort (n=905)** | | **5-year surveillance kidney allograft biopsy cohort excluding overlap (n=854)** | |
| --- | --- | --- | --- | --- |
| **Quantitative histologic measure (per 1-SD increase)** | **HR (95% CI)** | **P value** | **HR (95% CI)** | **P value** |
| **Nephron enlargement** |  |  |  |  |
| Mean proximal tubular area | 1.31 (0.98, 1.74) | 0.07 | 1.44 (1.05, 1.99) | 0.02 |
| Nephron scarring |  |  |  |  |
| ^a^Normal glomeruli among non-globally sclerosed glomeruli, % | 0.40 (0.29, 0.56) | <0.001 | 0.39 (0.27, 0.57) | <0.001 |
| ^a^Ischemic glomeruli among non-globally sclerosed glomeruli, % | 0.72 (0.60, 0.86) | <0.001 | 0.70 (0.57, 0.85) | <0.001 |
| Interstitium and tubular atrophy area fraction, % | 2.02 (1.34, 3.03) | <0.001 | 1.96 (1.24, 3.09) | <0.001 |
| Arteriosclerosis |  |  |  |  |
| Arterioles with hyalinosis, % | 1.29 (1.10, 1.52) | 0.002 | 1.33 (1.12, 1.57) | 0.002 |
| **Peritubular capillary rarefaction** |  |  |  |  |
| Mean peritubular capillary area | 0.66 (0.47, 0.94) | 0.02 | 0.62 (0.42, 0.90) | 0.01 |
| **Tubulointerstitial inflammation** |  |  |  |  |
| Inflammation area fraction, % | 1.08 (0.80, 1.46) | 0.63 | 1.12 (0.80, 1.57) | 0.51 |
| Inflammation foci density | 1.44 (1.10, 1.87) | 0.007 | 1.49 (1.12, 1.98) | 0.006 |
| C statistic (95% CI) | **0.853 (0.806, 0.891)** | | **0.871 (0.824, 0.907)** | |

HR=hazard ratio; CI=confidence interval; SD=standard deviation; PTC=peritubular capillary.

^a^Normal, ischemic, or other abnormal glomeruli are compositional categories among non-globally sclerosed glomeruli; other abnormal glomeruli are the omitted category.

**Supplemental Table 7**. Components of the 21-point Histologic CKD Score.

|  | **All score components** | |
| --- | --- | --- |
| **Quantitative histologic measure** | **Data-derived threshold** | **Points** |
| Mean proximal tubular area | >3,500 µm² | +3 |
| ^a^Normal glomeruli, % | ≤ 45% | +3 |
| ^a^Ischemic glomeruli, % | ≤ 20% | +2 |
| Interstitium and tubular atrophy area fraction, % | > 35% | +6 |
| Arterioles with hyalinosis, % | > 20% | +2 |
| Mean peritubular capillary area | ≤200 µm² | +1 |
| Inflammation area fraction, % | ≤ 5% | +1 |
| Inflammation foci density | >25/mm² | +3 |

^a^Among non-globally sclerosed glomeruli (normal, ischemic, or other abnormal).

**Supplemental Figures**

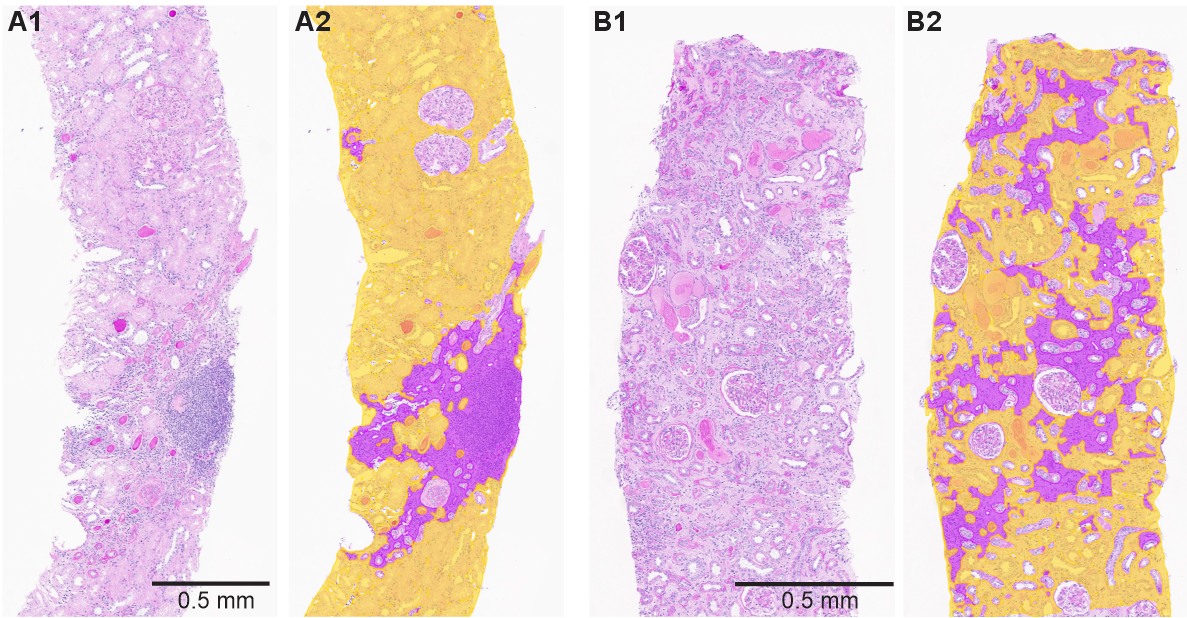

**Supplemental Figure 1**. Comparison of two clinically indicated native kidney biopsies showing contrasting patterns of interstitial inflammation density (purple). **A**) This patient was diagnosed with Sjogren’s syndrome, had 23% interstitial inflammation and an inflammation density of 11.4 foci per mm². **B**) This patient was diagnosed with chronic tubulointerstitial nephropathy, and their biopsy had 25% interstitial inflammation and an inflammation density of 43.8 foci per mm². The same sections are shown without (**A1** and **B1**) and with (**A2** and **B2**) tubulointerstitial inflammation (purple) and tubulointerstitium without inflammation (yellow) segmentation.

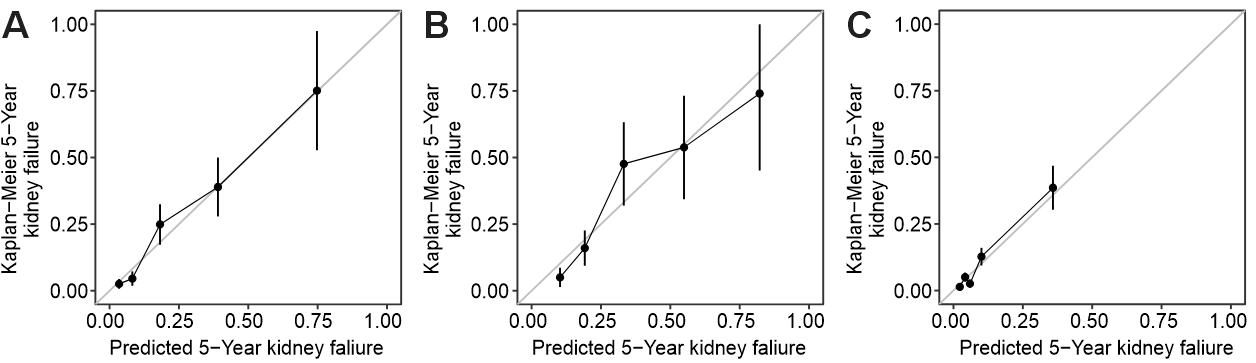

**Supplemental Figure 2.** Observed versus predicted 5-year risk of kidney failure across quintiles of predicted risk from the Histologic CKD Score in (A) the native kidney biopsy cohort, (B) the clinically indicated kidney allograft biopsy cohort, and (C) the 5-year surveillance kidney allograft biopsy cohort. Vertical lines represent 95% confidence intervals.

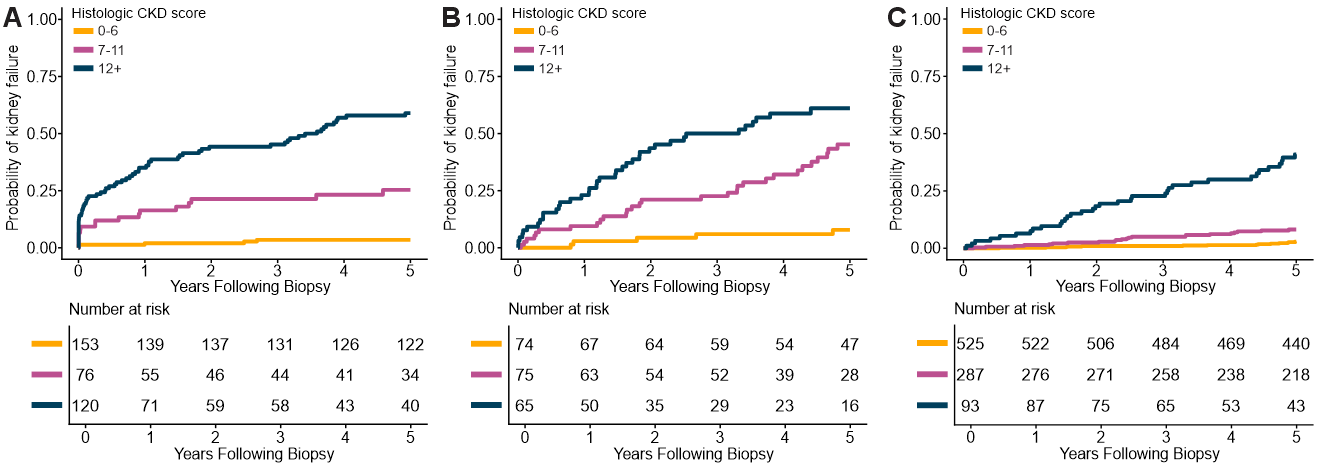

**Supplemental Figure 3**. Five-year probability of death-censored kidney failure by Histologic CKD Score category. Panels A-C show the 21-point score in the native kidney biopsy, clinically indicated allograft biopsy, and 5-year surveillance allograft biopsy cohorts, respectively. Score categories were 0–6, 7–11, and ≥12.

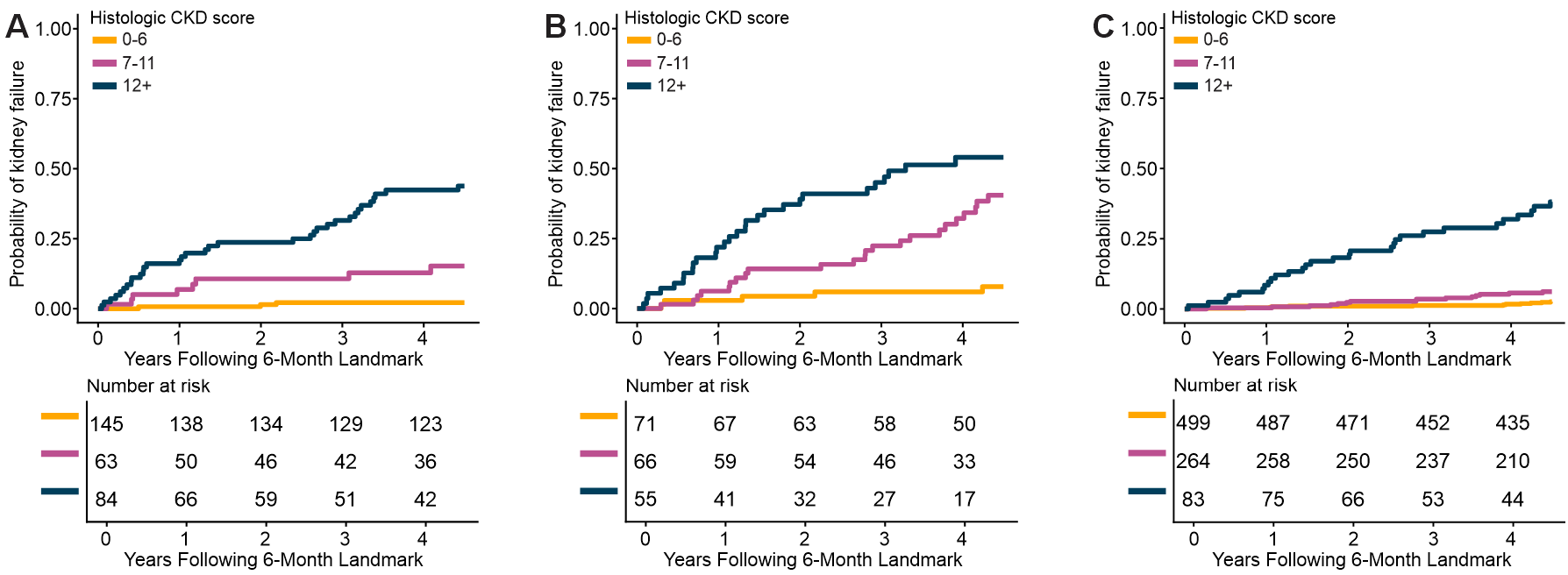

**Supplemental Figure 4**. Probability of death-censored kidney failure by Histologic CKD Score category from the 6-month post biopsy landmark. Panels A-C show the 21-point score in the native kidney biopsy, clinically indicated allograft biopsy, and 5-year surveillance allograft biopsy cohorts, respectively. Score categories were 0–6, 7–11, and ≥12.

**Supplemental References**

1. Janowczyk A, Zuo R, Gilmore H, et al. HistoQC: an open-source quality control tool for digital pathology slides. JCO Clin Cancer Inform. 2019;3:1-7. doi:10.1200/CCI.18.00157

2. Denic A, Asghar MS, Stetzik L, et al. Chronic changes on kidney histology by a multiclass artificial intelligence model. Kidney Int Rep. 2025;10(8):2668-2679. doi:10.1016/j.ekir.2025.05.035

3. Denic A, Bogojevic M, Mullan AF, et al. Prognostic implications of a morphometric evaluation for chronic changes on all diagnostic native kidney biopsies. J Am Soc Nephrol. 2022;33(10):1927-1941. doi:10.1681/ASN.2022030234

4. Denic A, Mullan AF, Alexander MP, et al. An improved method for estimating nephron number and the association of resulting nephron number estimates with chronic kidney disease outcomes. J Am Soc Nephrol. 2023;34(7):1264-1278. doi:10.1681/ASN.0000000000000124

5. Asghar MS, Denic A, Mullan AF, et al. Age-based versus young-adult thresholds for nephrosclerosis on kidney biopsy and prognostic implications for CKD. J Am Soc Nephrol. 2023;34(8):1421-1432. doi:10.1681/ASN.0000000000000171

6. Weibel ER, Gomez DM. A principle for counting tissue structures on random sections. J Appl Physiol. 1962;17(2):343-348. doi:10.1152/jappl.1962.17.2.343

7. Denic A, Lieske JC, Chakkera HA, et al. The substantial loss of nephrons in healthy human kidneys with aging. J Am Soc Nephrol. 2017;28(1):313-320. doi:10.1681/ASN.2016020154

8. Maleszewski JJ, Lai CK, Veinot JP. Anatomic considerations and examination of cardiovascular specimens (excluding devices). In: Buja LM, Butany J, eds. Cardiovascular Pathology. 4th ed. Academic Press; 2016:1-56. doi:10.1016/B978-0-12-420219-1.00001-X
